# Advancing Scalable Dementia Prevention: Psychological Well-Being and Multidimensional Secondary Outcomes of the Online Arts- and Mindfulness-Based *REMIND*er Randomized Controlled Study

**DOI:** 10.64898/2026.12.10.26370116

**Authors:** Miranka Wirth, Selina Stamer, Karla Paola Reif, Paula Böhme, Adrianna Lipska-Dieck, Olivia Braunholz, Sabine C. Koch, René Mauer, Maxie Luft, Olga Klimecki

## Abstract

Scalable, multimodal interventions targeting modifiable dementia risk factors may promote health and well-being in older adults. In the *REMIND*er pilot randomized controlled study, cognitively unimpaired older adults were assigned to a six-week online multimodal mind–body group intervention integrating music, dance movement, and mindfulness, either immediately (early) or after a waiting period (delayed). Multidimensional secondary outcomes were assessed using Cohen’s *d* and linear mixed-effects models. As-treated analyses (n=57; mean age=69.3 years; 78.9% female) indicated small-to-medium-sized effects favoring the intervention for psychological well-being (early: d = 0.50, 95% CI: 0.11, 0.89; delayed: d = 0.45, 95% CI: 0.10, 0.81) and life satisfaction (delayed: d = 0.54, 95% CI: 0.07, 1.01), and mindfulness (early: d = 0.34, 95% CI: 0.08, 0.60). Post-intervention evaluation (n=48) indicated high program satisfaction and perceived multidimensional benefits in everyday life. The online arts- and mindfulness-based group intervention may promote positive psychological functioning, particularly psychological well-being, in older adults. Confirmatory trials are needed to establish its relevance for dementia prevention.

## 1 Introduction

Population aging and the projected increase in dementia prevalence underscore the need for scalable non-pharmacological prevention strategies (Livingston et al., 2024; World Health Organization, 2026). Beyond established vascular and lifestyle risk factors, growing evidence highlights the relevance of psychosocial factors, including depression, loneliness, and purpose in life (Fratiglioni et al., 2020; Marchant et al., 2026; Rodriguez et al., 2025). These findings support a shift from targeting individual risk factors towards multidimensional approaches that address both risk and protective factors to promote brain health, well-being, and resilience in later life (Rodriguez et al., 2025; World Health Organization, 2005).

In this context, animal research on environmental enrichment highlights the potential of multimodal stimulation to promote neuroplasticity and healthy brain aging (Kempermann, 2019). Similarly, multidomain lifestyle interventions combining, e.g., physical, cognitive, and psychosocial stimulation may promote healthy aging by targeting multiple dementia risk factors, with evidence suggesting larger effects than unimodal interventions (Kivipelto et al., 2018; Livingston et al., 2024; Roach et al., 2025; Rosenberg et al., 2020). Established approaches, such as the FINGER trial and its cross-cultural adaptations, target multiple risk factors through distinct (or modular) intervention components (Baker et al., 2025; Crivelli et al., 2026; Ngandu et al., 2015; Zülke et al., 2024). While such approaches have demonstrated benefits in older adults, their implementation may require considerable resources and coordination, potentially limiting scalability.

In parallel, arts- and mindfulness-based interventions are gaining recognition as promising integrated approaches to public health and healthy aging (Klimecki et al., 2019; Lutz et al., 2021; Sajnani et al., 2026). Multimodal mind–body group interventions integrating creative arts, such as music and dance, and mindfulness practices can simultaneously engage motor, cognitive, sensory, emotional, and social stimulation within a single experience, thereby complementing modular multidomain programs. Grounded in embodied cognition frameworks, these integrated approaches emphasize the dynamic interplay between the body, mind, and social and physical environments (Dzwiza-Ohlsen & Kempermann, 2023; Kempermann, 2022; Wirth et al., 2025). By simultaneously engaging multiple interacting brain systems, arts- and mindfulness-based interventions may offer a holistic approach to promote brain health and resilience in later life (Basso et al., 2021; Dhami et al., 2015; Foster Vander Elst et al., 2023; Tang et al., 2015).

Accordingly, systematic reviews and meta-analyses have reported benefits of arts- and dance-based interventions across cognitive, physical, psychological, and potentially social domains of health and well-being in older adults without dementia (Hewston et al., 2021; Jaldin et al., 2025; Mattle et al., 2020; Podolski et al., 2023; Quinn et al., 2025; Zhang et al., 2025). Dance-based interventions may also play a role in fostering real-time social engagement and connectedness (Koch et al., 2019; Podolski et al., 2023; Wirth et al., 2025). Indeed, some studies suggest that such interventions, whether delivered in person or remotely, may reduce loneliness and improve positive social relations with others (Alves, 2013; Shim et al., 2024). Furthermore, dance and dance/movement therapy can be integrated with mindfulness practices to enhance awareness of bodily sensations, movement, and emotional experiences (Shim et al., 2024). Taken together, the emerging evidence underscores the need for high-quality studies to systematically evaluate the multidimensional health and well-being benefits of multimodal mind–body group interventions in older adults.

Translating multimodal intervention approaches into population-level prevention strategies requires accessible, scalable, and feasible delivery formats (Brodaty et al., 2025; Demnitz-King et al., 2025). Live-streamed, home-based, interactive group interventions may reduce geographical and mobility-related barriers, while preserving the guided participation and real-time social interaction characteristic of in-person interventions. Emerging randomized controlled studies suggest that online multimodal mind–body group interventions (including dance and other mind–body practices) are feasible, safe, acceptable, and effective among older adults, including those with clinical symptoms (Barnes et al., 2024; Harrison et al., 2024; Hewston et al., 2026; Li et al., 2022; Liu et al., 2026; Seidler et al., 2017). Given the integrated nature of such interventions, multidimensional outcome frameworks can help identify responsive domains across cognitive, physical, psychological, and social functioning (Cornaro & Koch, 2024; Fonseca et al., 2025) and inform sensitive outcome selection for future confirmatory trials.

The *REMIND*er pilot randomized controlled study (NCT06530277) evaluated a six-week, fully remote multimodal mind–body group intervention integrating music, dance/movement, mindfulness, and social interaction in cognitively unimpaired older adults (Wirth et al., 2025). The primary analysis demonstrated feasibility, acceptability, and safety with no significant between-group differences in health-related well-being, as assessed using the Short Form Health Survey 12 (SF-12) (Stamer et al., 2026). The present exploratory secondary analysis adopted a multidimensional outcome framework and examined intervention-related changes across cognitive, physical and sensory, psychological and emotional, social, and lifestyle domains, alongside qualitative participant-reported outcomes and program evaluations. Together, these findings aim to inform intervention refinement and the design of future confirmatory trials.

## 2 Material and methods

Detailed information on the design, procedures, and methodology of the *REMIND*er study is documented in the study protocol (Wirth et al., 2025). The study was approved by the Ethics Committee of the Technische Universität Dresden (Dresden, Germany, SR-EK-477112023, date of first approval: April 2, 2024) and was conducted in accordance with the declaration of Helsinki. The study was registered on ClinicalTrials.gov (Identifier: NCT06530277, date of first submission: July 27, 2024) and followed the Consolidated Standards of Reporting Trials (CONSORT) reporting guideline (Eldridge et al., 2016). The CONSORT 2025 checklist is provided in the Supplementary Material (**Table S1**).

The present study reports secondary outcomes of the *REMIND*er pilot randomized controlled study, including multidimensional quantitative outcomes and qualitative participant-reported findings. Results of the primary outcomes of feasibility and health-related well-being, assessed using the SF-12, were reported previously (Stamer et al., 2026). Here, we extend these findings by investigating intervention effects across multiple domains, including cognitive, physical, emotional, social, and lifestyle outcomes, as well as additional exploratory and observational outcomes.

### 2.1 Study design

The *REMIND*er study was a pilot randomized controlled study that investigated the feasibility and impact of an online six-week multimodal mind–body group intervention (Wirth et al., 2025). The study was conducted in a fully remote format under the supervision of the German Center for Neurodegenerative Diseases (DZNE) in Dresden, Germany. The study used an AB-BA crossover design. Participants were assigned to an early intervention group (AB) or a control group that received the *REMIND*er intervention after the early intervention group (here referred to as delayed intervention group [BA]). Two randomized replacement lists (one for each intervention arm) were used as replacement pool for participants, who dropped out prior to each intervention period. Statistical analyses of secondary outcomes were carried out in the as-treated sample, i.e. in those participants who fulfilled the minimum dose criterium of attending a minimum of six (50.0%) of all sessions.

The *REMIND*er study included following phases: study enrollment (t0), baseline/pre-intervention assessment (t1), followed by a six-week intervention or no-intervention period, post-intervention assessment (t2), followed by another delayed six-week intervention or no-intervention period, and post-delayed intervention/follow-up assessment (t3) after week 12. The early intervention group (AB) received the first *REMINDer* intervention between t1 and t2. The delayed intervention group (BA) received an identical intervention between t2 and t3. The design allowed assessment of the *REMIND*er intervention using a cross-over format. No washout period was implemented due to the low-risk, non-pharmacological nature of the intervention.

### 2.2 Intervention

Details on the intervention are provided in our previous publications (Stamer et al., 2026; Wirth et al., 2025). In brief, the *REMIND*er intervention was adapted from the open-access *REMIND* program and manual (Nicotra et al., 2022), as developed previously by our team in collaboration with experts in dance/movement therapy. The fully remote six-week *REMIND*er intervention was administered via live-streamed, home-based, interactive (two-way) video conferencing to participants during the active intervention period. The program consisted of two one-hour sessions per week (a total of 12 sessions). Sessions were led by two facilitators, one instructor certified in dance/movement therapy and the other instructor certified in mindfulness practice. Each instructor had experience in facilitating mind–body group interventions for older adults.

Participation in the *REMIND*er program required no prior experience, and activities were specifically adapted to the needs and abilities of older adults. Over the course of the six-week intervention, activities progressively incorporated developmental movement patterns, namely fundamental whole-body coordination patterns that support efficient, integrated movement, as conceptualized by the “*Bartenieff Fundamentals”* (Hackney, 2003). Every session adhered to a structured manual with a three-phase structure: ten minutes of warm-up and welcome, around forty minutes of core activities, and ten minutes of relaxation and reflection. During each session, study personnel monitored participants to provide technical assistance and respond to potential adverse events.

The comparator condition was a passive control condition. Participants in the control group received no structured intervention and were instructed to maintain their usual daily routines.

### 2.3 Participants

Eligible older adults were recruited from the general population across Germany via multiple public outreach channels, including flyers, advertisements and posts on social media, newspapers, newsletters, websites, online forums of public health insurances, public health associations, senior citizens associations, public outreach events, and personal contacts.

Detailed inclusion and exclusion criteria have been described previously (Wirth et al., 2025). Briefly, all participants were healthy, German-speaking, retired adults aged 60 years or older, had access to and were able to use digital devices with internet connectivity, and were available for all study procedures. Exclusion criteria comprised regular engagement in aerobic or mind–body exercise, physical or sensory impairments, diagnosed cognitive, neurological, psychiatric, or motor disorders, severe chronic medical conditions limiting physical activity, substance abuse, or concurrent participation in other research studies. Evaluation of study eligibility was performed via telephone screening by the study team. Written informed consent was obtained from each participant.

### 2.4 Randomization

Participants were randomly assigned to one of the two intervention arms using block randomization stratified by age and sex with a 1:1 allocation ratio. Randomization was done by the study team using a computer-based algorithm (randomly generated numbers in Excel). Strata were predefined based on age group (60–69, 70–79, and ≥80 years) and sex (women, men). To accommodate couples participating together, spouses were allocated to the same intervention group. Detailed information on randomization can be found in the study protocol (Wirth et al., 2025).

### 2.5 Baseline variables

To characterize the sample, self-reported demographic characteristics, anthropometric measures, and psychological characteristics were collected. (1.) Demographic variables included age (years), sex, language, educational characteristics (years of education, highest school qualification, and highest level of education), housing status, and marital status, (2.) anthropometric measures included body mass index (BMI; calculated as self-reported weight [kg] divided by self-reported height squared [m²]), and (3.) psychological characteristics included the Scope of Action Index (SAI; Stahl et al., 2024), the short-form of the German version of the Geriatric Depression Scale (GDS; Gauggel & Birkner, 1999; Yesavage et al., 1982), and the Brief Resilience Scale (BRS; Chmitorz et al., 2018).

Educational characteristics were assessed at baseline using three complementary indicators: years of education, highest school qualification, and highest level of education. Years of education were recorded as the total number of years of formal education. The recoded highest school qualification referred to the highest school-leaving certificate obtained, whereas the highest level of education included vocational training and university-level qualifications, and postgraduate qualifications. Where applicable, the original German response categories were mapped to the International Standard Classification of Education (ISCED 2011) by the study authors, using the official ISCED mapping for Germany, **freely available from** the UNESCO Institute for Statistics (UIS) (UNESCO Institute for Statistics, 2025).

Psychological characteristics were assessed at baseline using the following instruments: A 12-item version of the SAI assesses psychological flexibility, defined as the ability to accept circumstances in life that are beyond deliberate control while exercising one’s remaining agency. Higher SAI scores (possible range of the 12-item version: 0 to 108) indicate greater levels of psychological flexibility (Stahl et al., 2024). The 15-item GDS measures depressive symptoms in older adults. Greater GDS scores (possible range: 0 to 15) indicate greater levels of depressive symptoms (Yesavage et al., 1982). The 6-item BRS measures a person’s ability to recover from negative events. Greater BRS scores (possible range 1 to 5) indicate greater levels of psychological resilience (Chmitorz et al., 2018).

### 2.6 Multidimensional outcomes

All behavioral data, including self-report questionnaires and an adapted neuropsychological test, were collected through unsupervised digital assessments administered via the licensed survey platform LimeSurvey (limesurvey.org). Details on secondary outcome measures and digital assessments are documented in the study protocol (Wirth et al., 2025) and in the Supplementary Material (**Table S2**).

Secondary outcomes included measures across cognitive, physical and sensory, psychological and emotional, social, and lifestyle domains, as well as exploratory and observational outcomes. For clarity and conciseness, corresponding references for the individual secondary outcome measures are provided in **Table S2**. Where available, short forms were used to reduce assessment burden. The instructions of the outcome instruments were systematically adapted to ensure suitability for the unsupervised digital administration. Note that scoring direction varied across questionnaires, with higher scores reflecting either more or less favorable outcomes, as detailed in the **Table S2**.

#### 2.6.1 Cognitive measures

Subjective (perceived) cognitive performance was assessed using the 12-item Everyday Cognition Scale (ECog-12). Objective cognitive performance was assessed by verbal episodic memory using the Word List Memory Test (WLMT; immediate recall, delayed recall, and recognition) adapted from the neuropsychological battery of the Consortium to Establish a Registry for Alzheimer’s Disease (CERAD).

#### 2.6.2 Physical and sensory measures

Physical and sensory outcomes included frailty, assessed by the Tilburg Frailty Indicator (TFI), interoceptive body awareness, assessed by the Multidimensional Assessment of Interoceptive Awareness, Version 2 (MAIA-2; 4-item subscale: noticing), and body self-efficacy, specifically self-confidence in physical capabilities and functioning, assessed by the Body Self-Efficacy Scale (BSE).

#### 2.6.3 Psychological and emotional measures

Measures of positive psychological functioning included psychological well-being, emotional well-being, life satisfaction, and mindfulness. Measures of psychological distress included perceived stress and symptoms of anxiety. Psychological well-being was assessed by the 18-item Psychological Well-Being Scale (PWB), emotional well-being was assessed by the Heidelberg State Inventory (HSI), life satisfaction was assessed by the General Life Satisfaction Short Scale (German: Kurzskala zur Erfassung der Allgemeinen Lebenszufriedenheit, L1), and mindfulness was assessed by the Freiburg Mindfulness Inventory (German: Freiburger Fragebogen zur Achtsamkeit, FAA). Negative psychological outcomes included perceived stress, assessed by the Perceived Stress Scale (PSS), and symtpoms of anxiety, assessed by the short-form State-Trait Anxiety Inventory (STAI).

#### 2.6.4 Social measures

Social outcomes included perceived loneliness, assessed by the Loneliness Scale-SOEP (LS-S), Version of the German Socio-Economic Panel Study (SOEP), and perceived social closeness, assessed by the Inclusion of Other in the Self Scale (IOS) to family and friends (IOS, near), and the broader community (IOS, far).

#### 2.6.5 Lifestyle measures

Lifestyle outcomes included physical activity, assessed by the Physical Activity Scale for the Elderly (PASE), social activity, assessed by the 6-item Lubben Social Network Scale (LSNS-6), and sleep quality, assessed by the 4-item Jenkins Sleep Scale (JSS-4).

#### 2.6.6 Exploratory and observational measures

These included general self-efficacy, assessed by the General Self-Efficacy Scale (German: Skala zur Allgemeinen Selbstwirksamkeit, SWE), and multidimensional functioning related to dance/movement therapy, assessed by the Dunphy Outcomes Framework, 18-item self-report short version (DOF-BREVE-SR).

### 2.7 Monitoring and evaluation survey

As described in the study protocol (Wirth et al., 2025), the intervention program was evaluated using voluntary weekly self-report monitoring and a study-specific post-intervention evaluation survey comprising closed- and open-ended items. Weekly assessments included the German version of the World Health Organization-Five Well-Being Index (WHO-5; Brähler et al., 2007; Topp et al., 2015), a 5-item self-report measure of well-being (Note, the instruction was adapted such that the reference period was “*this week*”). WHO-5 total scores were calculated by summing the five item scores and multiplying them by four, yielding a total score of 0 to 100, with higher scores indicating greater well-being. In addition, a study-specific item assessed the overall satisfaction with that week’s two intervention sessions. Satisfaction was rated on a scale of 0 to 100, with higher scores indicating greater satisfaction.

Participants further completed a post-intervention evaluation survey comprising closed- and open-ended questions. Eleven closed-ended items assessed satisfaction with the technical implementation, program structure and content, interest in future participation, and preferences for program format and design. Satisfaction and agreement were rated on five-point Likert-type scales, while program preferences were assessed using predefined response categories. Six open-ended questions addressed (1.) positive and (2.) unfavorable aspects of the online program, (3.) suggestions for improvement, (4.) willingness to recommend the online program, (5.) perceived changes in everyday life, and (6.) technical experience during the intervention.

### 2.8 Analytical procedures

#### 2.8.1 Sample size

The overall sample size of the *REMIND*er study was determined on the basis of feasibility, particularly the expected adherence rate, and practical considerations; details and the sample size calculation are provided in the study protocol (Wirth et al., 2025).

#### 2.8.2 Statistical analysis of secondary outcomes

Statistical analysis of the secondary outcomes was carried out in the as-treated sample, based on those participants, who completed at least 50% of scheduled intervention sessions (i.e., ≥ 6 out of 12 sessions), consistent with our previous study (Stamer et al., 2026). Blinding of the statistical analysis team to group allocation was not maintained for the analysis of secondary outcomes. The analytic procedures for the *REMIND*er study were pre-defined in the study protocol (Wirth et al., 2025). The statistical analyses were performed using R (version 4.5.1) (R Core Team, 2020) and RStudio (version 2025.5.1.513) (Posit Team, 2025).

Given the pilot nature of this secondary-outcome analysis, we emphasised estimation of intervention effects rather than statistical significance. Standardised effect sizes (Cohen’s *d*) and their 95% confidence intervals (CI) were highlighted in the main text, with corresponding unstandardised linear-model estimates and their 95% CI reported in the results tables. Interpretation focused on the magnitude, direction, and precision of the estimated effects to generate hypotheses and inform the design of future confirmatory trials. No correction for multiple comparisons was applied. The reporting is consistent with recommendations of the CONSORT extension for randomised pilot and feasibility trials (Eldridge et al., 2016).

Baseline characteristics of the as-treated sample and of the two intervention-order groups (early intervention group [AB], delayed intervention group [BA]) were summarised using descriptive statistics, reporting absolute frequencies and percentages for categorical variables and means with standard deviations for continuous variables. For each of the secondary and exploratory outcomes, means and standard deviations were calculated for each group (early intervention group [AB], delayed intervention group [BA]) and each time point (t1, t2, t3).

Between-group comparisons were evaluated primarily descriptively using a standardized effect size for pretest–posttest–control designs. Specifically, we computed bias-corrected standardized mean differences (*d*) (Morris, 2008), defined as the difference in mean change between the treated and control condition during each intervention period, standardized by the pooled pre-test standard deviation and multiplied by the small-sample bias-correction factor. Its sampling variance was calculated following Morris and DeShon (2002); the corresponding equations are provided in the **Supplementary Material.**

Effect sizes are reported with 95% Wald (normal-approximation) confidence CI and were computed using complete pre–post pairs, because the pre–post correlation required for the variance estimate can only be obtained for participants with observations at both time points. The magnitude of the effect size was interpreted as small (≈ 0.2), medium (≈ 0.5), or large (≈ 0.8), applied to the absolute value (Cohen, 1988). The effect-size analysis is considered exploratory and hypothesis-generating. Descriptive statistics used to calculate between-group effect sizes are provided in the Supplementary Material (**Tables S3**) to facilitate future meta-analytic research.

Exploratory linear mixed-effects models were fitted separately for each outcome variable to account for the repeated measurements across the three assessment time points, using the *lme4* (version 2.1.0) (Bates et al., 2015) and *lmerTest* (version 3.2.1) (Kuznetsova et al., 2017) packages. Group, time, and the group × time interaction were included as fixed effects, and a random intercept for each participant was included to account for individual differences. No additional covariates were included.

Statistical models were estimated using restricted maximum likelihood and all available observations, allowing participants with incomplete data to contribute to model estimation under a missing-at-random assumption. Estimated marginal means were derived from each model using the *emmeans* package (version 2.0.4) (Lenth & Piaskowski, 2026). Pairwise contrasts were computed to examine changes between adjacent assessment time points (t1 to t2 and t2 to t3) and to compare these changes between groups (difference-in-differences interaction contrasts, in the treated-minus-untreated direction). Estimates are reported with 95% CI and *p*-values. Contrasts were tested using t-tests with Kenward–Roger approximation of the degrees of freedom and a two-sided significance level of α = 0.05. No correction for multiple testing was applied.

#### 2.8.3 Descriptive analysis of the monitoring and evaluation survey

For the weekly monitoring, subjective well-being (WHO-5) and intervention satisfaction were analyzed descriptively using group-specific means and standard deviations for each intervention week. Responses to the closed-ended post-intervention evaluation items were summarized descriptively using absolute and relative frequencies.

Open-ended responses were analyzed using qualitative content analysis according to Mayring (2022). A combined structuring and summarizing approach was applied, with the open-ended questions serving as overarching thematic frameworks. The analysis was conducted manually by one researcher. It involved paraphrasing and generalizing relevant text passages, followed by two stages of reduction to condense the material and develop a hierarchical category system. Categories were developed using both deductive (theory-driven) and inductive (data-driven) approaches. Deductive categories were guided by the structure and content of *REMIND*er and its multidimensional outcome framework of potential effects across physical, cognitive, emotional, sensory, and social domains (Cornaro & Koch, 2024; Nicotra et al., 2022). Inductive categories were derived from participinats’ responses. Throughout the analysis, categories were continuously reviewed, refined, and merged where content overlaps occurred. Main categories represented overarching thematic dimensions, while subcategories captured more specific aspects of participants’ responses. A separate category system was developed for each open-ended question. Illustrative participant quotations were selected to exemplify the identified categories. Original German quotations were translated into English using DeepL Translator (DeepL SE, 2026) and reviewed for accuracy.

## 3 Results

### 3.1 Baseline characteristics

Recruitment took place from April 25, 2024 to July 31, 2024. Data collection was completed on December 05, 2024. *N* = 91 participants were assessed for eligibility, of which *n* = 71 were randomized into the intervention arms and replacement lists. A detailed description of participant allocation, number of excluded participants and respective reasons is provided in the primary outcome publication (Stamer et al., 2026).

The participant flow chart of the as-treated sample is shown in **Figure 1**. *N* = 57 participants with a mean age of 69.3 (*SD*: 5.5) years fulfilled the minimum intervention dose criterion and were included in the as-treated analysis, with *n* = 28 in the early intervention group (AB) and *n* = 29 for the delayed intervention group (BA).

**Figure 1:**
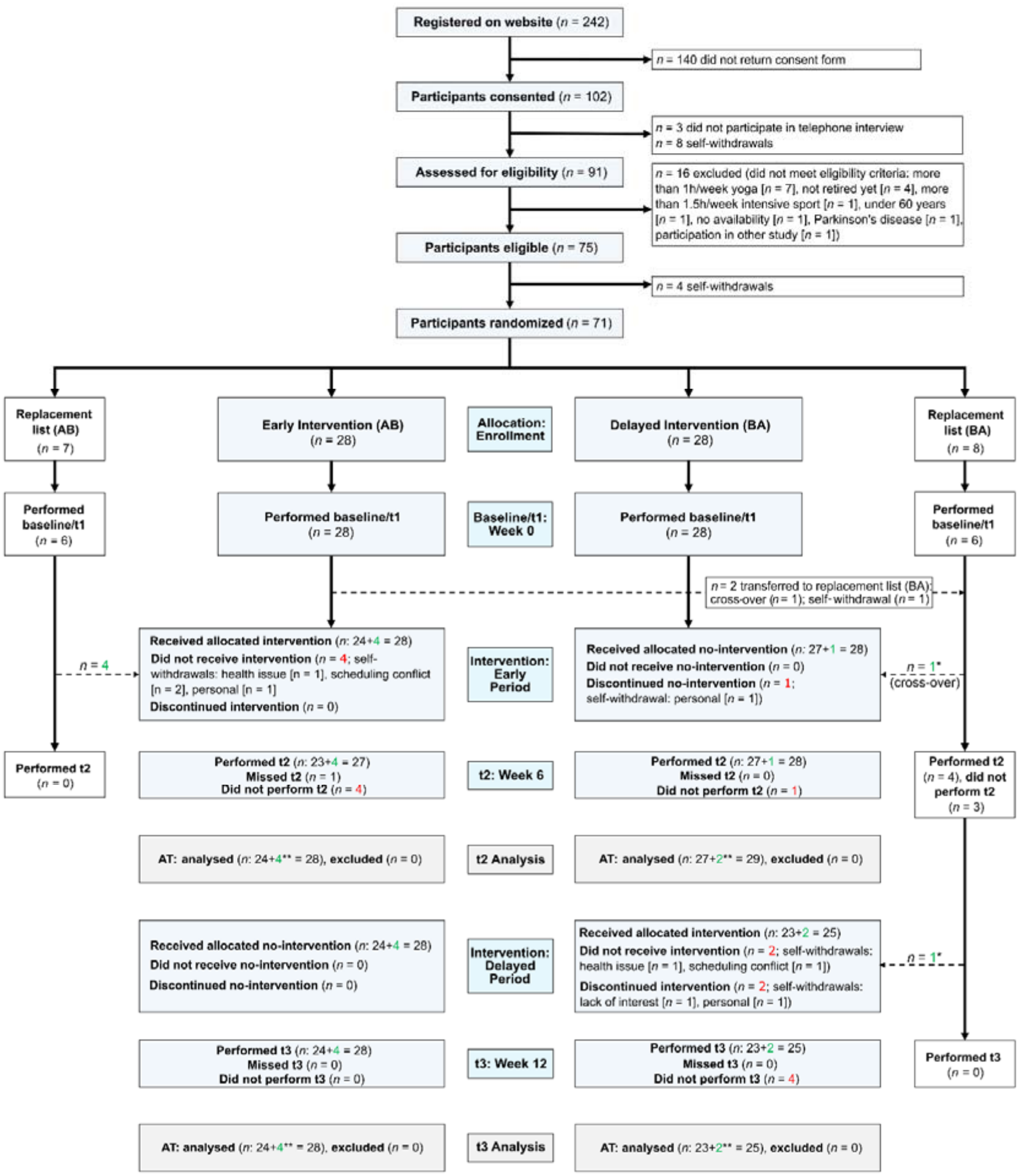
CONSORT flow diagram of study enrollment and randomization. CONSORT flow diagram for the as-treated sample, depicting enrolment, randomization, and outcome assessment in the two intervention arms of the REMINDer study. Dropout cases are shown in red, replacements cases are shown in green. Baseline/pre-intervention assessment (t1) included n = 57 participants with n = 28 in the early intervention group (AB) and n = 29 in the delayed intervention group (BA). Post-intervention assessment (t2) included n = 57 participants (AB: n = 28; BA: n = 29). Note: n = 1 participant in the AB group did not provide data at t2. Post-delayed intervention/follow-up assessment (t3) included n = 53 participants (AB: n = 28; BA: n = 25). **\*Special cases:** n = 1 cross-over case was included in the delayed intervention group (BA) for the as-treated analysis at t1, t2, and t3. Cross-over means the participant crossed from the early intervention group (AB) to the BA replacement list and then to the delayed intervention group (BA). n = 1 late-replacement case was included in the delayed intervention group (BA) for the as-treated analysis at t1, t2, and t3. **\*\*Replacement cases:** Participants that were enrolled as replacement cases and received the intervention were included in the as-treated analysis based on the intervention arm they received. **Key:** AB, early intervention group; AT, as-treated; BA, delayed intervention group.

Descriptive characteristics of the as-treated sample at baseline are presented in **Table 1**. Of all participants, *n* = 45 (78.9%) were women and *n* = 12 (21.1%) were men. Participants had a mean of 16.03 (*SD*: 2.60) years of education. The intervention groups showed comparable characteristics in demographics and other relevant measures.

**Table 1.**
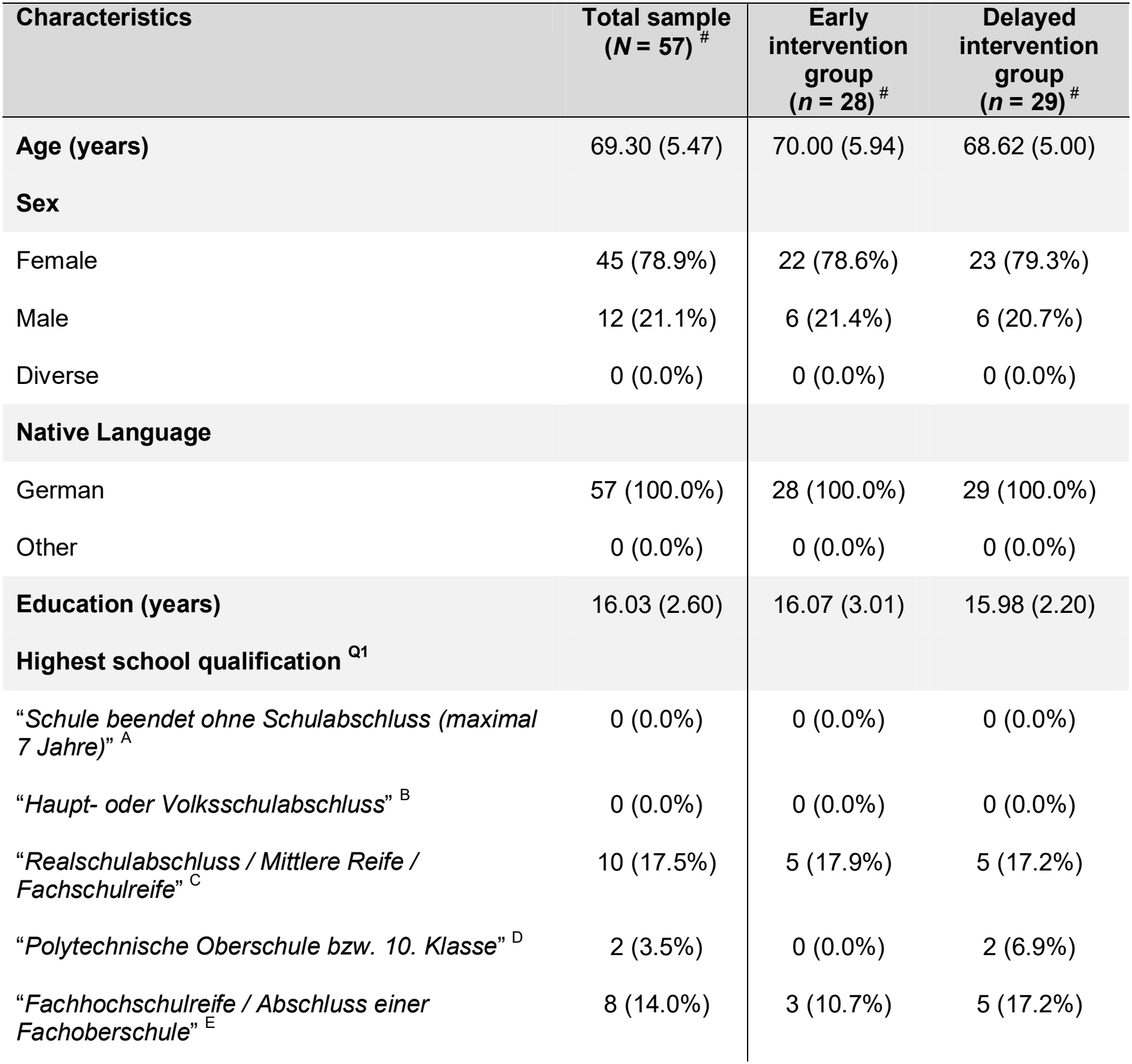
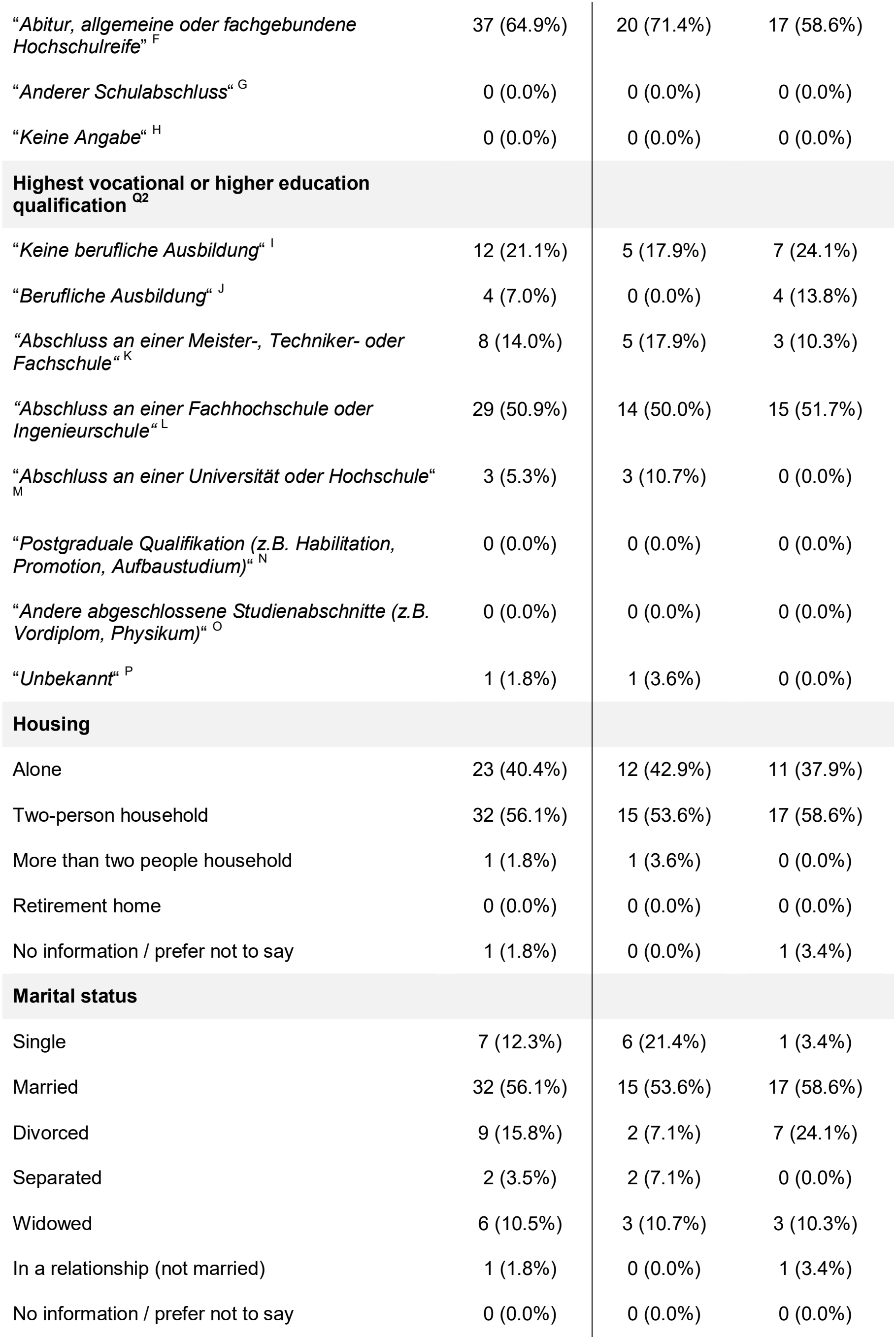
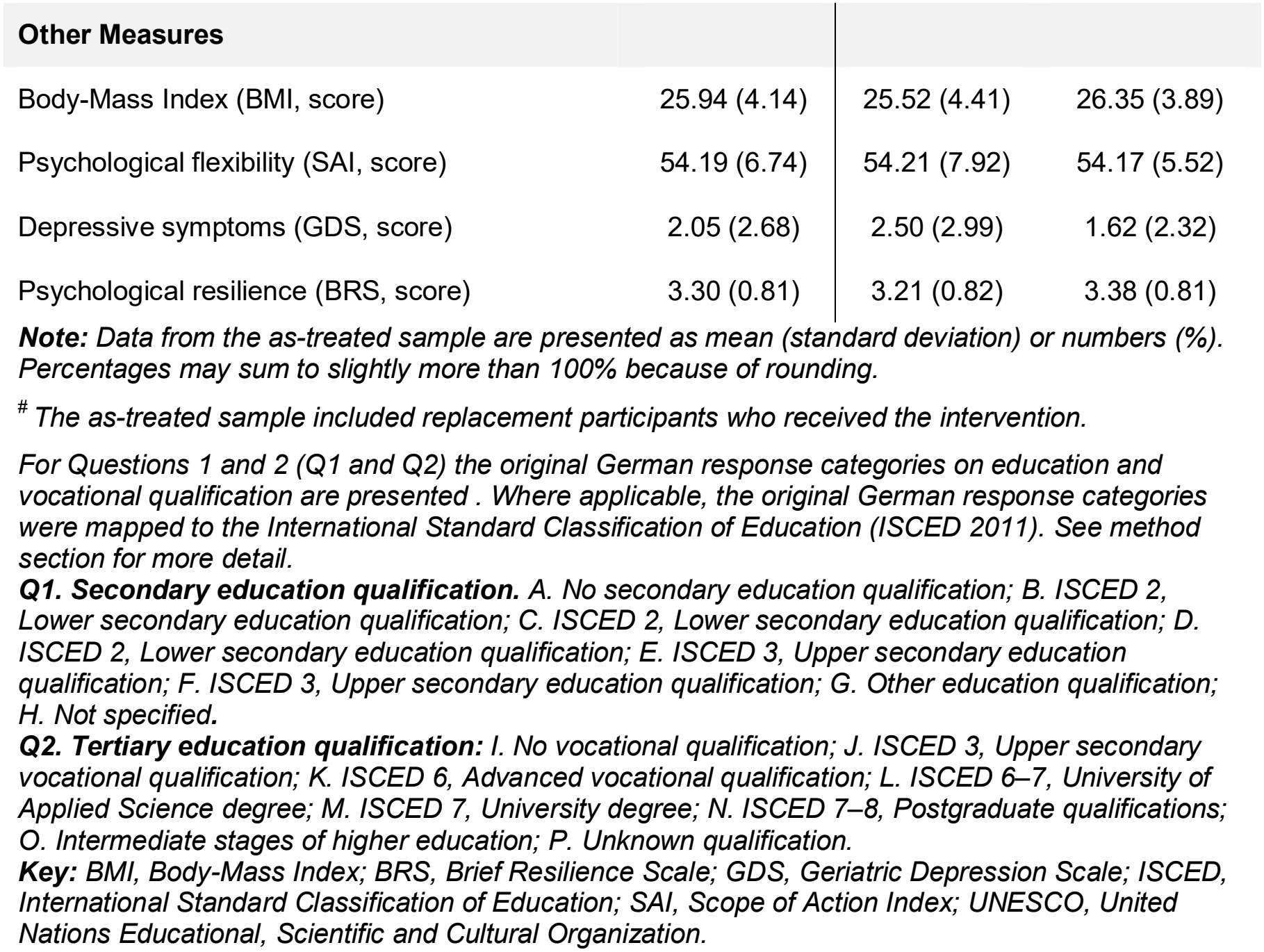
Participant characteristics of the as-treated sample.

| **Characteristics** | **Total sample<br>(*N* = 57)** <sup>#</sup> | **Early intervention group<br>(*n* = 28)** <sup>#</sup> | **Delayed intervention group<br>(*n* = 29)** <sup>#</sup> |
|---|---|---|---|
| **Age (years)** | 69.30 (5.47) | 70.00 (5.94) | 68.62 (5.00) |
| **Sex** |  |  |  |
| Female | 45 (78.9%) | 22 (78.6%) | 23 (79.3%) |
| Male | 12 (21.1%) | 6 (21.4%) | 6 (20.7%) |
| Diverse | 0 (0.0%) | 0 (0.0%) | 0 (0.0%) |
| **Native Language** |  |  |  |
| German | 57 (100.0%) | 28 (100.0%) | 29 (100.0%) |
| Other | 0 (0.0%) | 0 (0.0%) | 0 (0.0%) |
| **Education (years)** | 16.03 (2.60) | 16.07 (3.01) | 15.98 (2.20) |
| **Highest school qualification<sup>Q1</sup>** |  |  |  |
| “*Schule beendet ohne Schulabschluss (maximal 7 Jahre)*” <sup>A</sup> | 0 (0.0%) | 0 (0.0%) | 0 (0.0%) |
| “*Haupt- oder Volksschulabschluss*” <sup>B</sup> | 0 (0.0%) | 0 (0.0%) | 0 (0.0%) |
| “*Realschulabschluss / Mittlere Reife / Fachschulreife*” <sup>C</sup> | 10 (17.5%) | 5 (17.9%) | 5 (17.2%) |
| “*Polytechnische Oberschule bzw. 10. Klasse*” <sup>D</sup> | 2 (3.5%) | 0 (0.0%) | 2 (6.9%) |
| “*Fachhochschulreife / Abschluss einer Fachoberschule*” <sup>E</sup> | 8 (14.0%) | 3 (10.7%) | 5 (17.2%) |
| “*Abitur, allgemeine oder fachgebundene Hochschulreife*” <sup>F</sup> | 37 (64.9%) | 20 (71.4%) | 17 (58.6%) |
| “*Anderer Schulabschluss*“ <sup>G</sup> | 0 (0.0%) | 0 (0.0%) | 0 (0.0%) |
| “*Keine Angabe*“ <sup>H</sup> | 0 (0.0%) | 0 (0.0%) | 0 (0.0%) |
| **Highest vocational or higher education qualification<sup>Q2</sup>** |  |  |  |
| “*Keine berufliche Ausbildung*“ <sup>I</sup> | 12 (21.1%) | 5 (17.9%) | 7 (24.1%) |
| “*Berufliche Ausbildung*“ <sup>J</sup> | 4 (7.0%) | 0 (0.0%) | 4 (13.8%) |
| *“Abschluss an einer Meister-, Techniker- oder Fachschule“* <sup>K</sup> | 8 (14.0%) | 5 (17.9%) | 3 (10.3%) |
| *“Abschluss an einer Fachhochschule oder Ingenieurschule“* <sup>L</sup> | 29 (50.9%) | 14 (50.0%) | 15 (51.7%) |
| “*Abschluss an einer Universität oder Hochschule*“ <sup>M</sup> | 3 (5.3%) | 3 (10.7%) | 0 (0.0%) |
| “*Postgraduale Qualifikation (z.B. Habilitation, Promotion, Aufbaustudium)*“ <sup>N</sup> | 0 (0.0%) | 0 (0.0%) | 0 (0.0%) |
| “*Andere abgeschlossene Studienabschnitte (z.B. Vordiplom, Physikum)*“ <sup>O</sup> | 0 (0.0%) | 0 (0.0%) | 0 (0.0%) |
| “*Unbekannt*“ <sup>P</sup> | 1 (1.8%) | 1 (3.6%) | 0 (0.0%) |
| **Housing** |  |  |  |
| Alone | 23 (40.4%) | 12 (42.9%) | 11 (37.9%) |
| Two-person household | 32 (56.1%) | 15 (53.6%) | 17 (58.6%) |
| More than two people household | 1 (1.8%) | 1 (3.6%) | 0 (0.0%) |
| Retirement home | 0 (0.0%) | 0 (0.0%) | 0 (0.0%) |
| No information / prefer not to say | 1 (1.8%) | 0 (0.0%) | 1 (3.4%) |
| **Marital status** |  |  |  |
| Single | 7 (12.3%) | 6 (21.4%) | 1 (3.4%) |
| Married | 32 (56.1%) | 15 (53.6%) | 17 (58.6%) |
| Divorced | 9 (15.8%) | 2 (7.1%) | 7 (24.1%) |
| Separated | 2 (3.5%) | 2 (7.1%) | 0 (0.0%) |
| Widowed | 6 (10.5%) | 3 (10.7%) | 3 (10.3%) |
| In a relationship (not married) | 1 (1.8%) | 0 (0.0%) | 1 (3.4%) |
| No information / prefer not to say | 0 (0.0%) | 0 (0.0%) | 0 (0.0%) |
| **Other Measures** |  |  |  |
| Body-Mass Index (BMI, score) | 25.94 (4.14) | 25.52 (4.41) | 26.35 (3.89) |
| Psychological flexibility (SAI, score) | 54.19 (6.74) | 54.21 (7.92) | 54.17 (5.52) |
| Depressive symptoms (GDS, score) | 2.05 (2.68) | 2.50 (2.99) | 1.62 (2.32) |
| Psychological resilience (BRS, score) | 3.30 (0.81) | 3.21 (0.82) | 3.38 (0.81) |

***Note:*** *Data from the as-treated sample are presented as mean (standard deviation) or numbers (%). Percentages may sum to slightly more than 100% because of rounding.*
<sup>#</sup> *The as-treated sample included replacement participants who received the intervention.*
*For Questions 1 and 2 (Q1 and Q2) the original German response categories on education and vocational qualification are presented . Where applicable, the original German response categories were mapped to the International Standard Classification of Education (ISCED 2011). See method section for more detail.*
***Q1. Secondary education qualification.*** *A. No secondary education qualification; B. ISCED 2, Lower secondary education qualification; C. ISCED 2, Lower secondary education qualification; D. ISCED 2, Lower secondary education qualification; E. ISCED 3, Upper secondary education qualification; F. ISCED 3, Upper secondary education qualification; G. Other education qualification; H. Not specified**.***
***Q2. Tertiary education qualification:*** *I. No vocational qualification; J. ISCED 3, Upper secondary vocational qualification; K. ISCED 6, Advanced vocational qualification; L. ISCED 6–7, University of Applied Science degree; M. ISCED 7, University degree; N. ISCED 7–8, Postgraduate qualifications; O. Intermediate stages of higher education; P. Unknown qualification.*
***Key:*** *BMI, Body-Mass Index; BRS, Brief Resilience Scale; GDS, Geriatric Depression Scale; ISCED, International Standard Classification of Education; SAI, Scope of Action Index; UNESCO, United Nations Educational, Scientific and Cultural Organization.*

### 3.2 Results across multidimensional outcomes

Multidimensional secondary outcomes of the *REMIND*er study across five domains, together with exploratory and observational outcomes, are presented in **Table 2**. **Figure 2** illustrates intervention effects across the five secondary outcome domains. Intervention effects were assessed for both intervention groups (early intervention group, delayed intervention group) as between-group differences in changes during the early (t1 to t2) and delayed (t2 to t3) intervention periods using standardized effect sizes and linear mixed-effects models.

**Figure 2:**
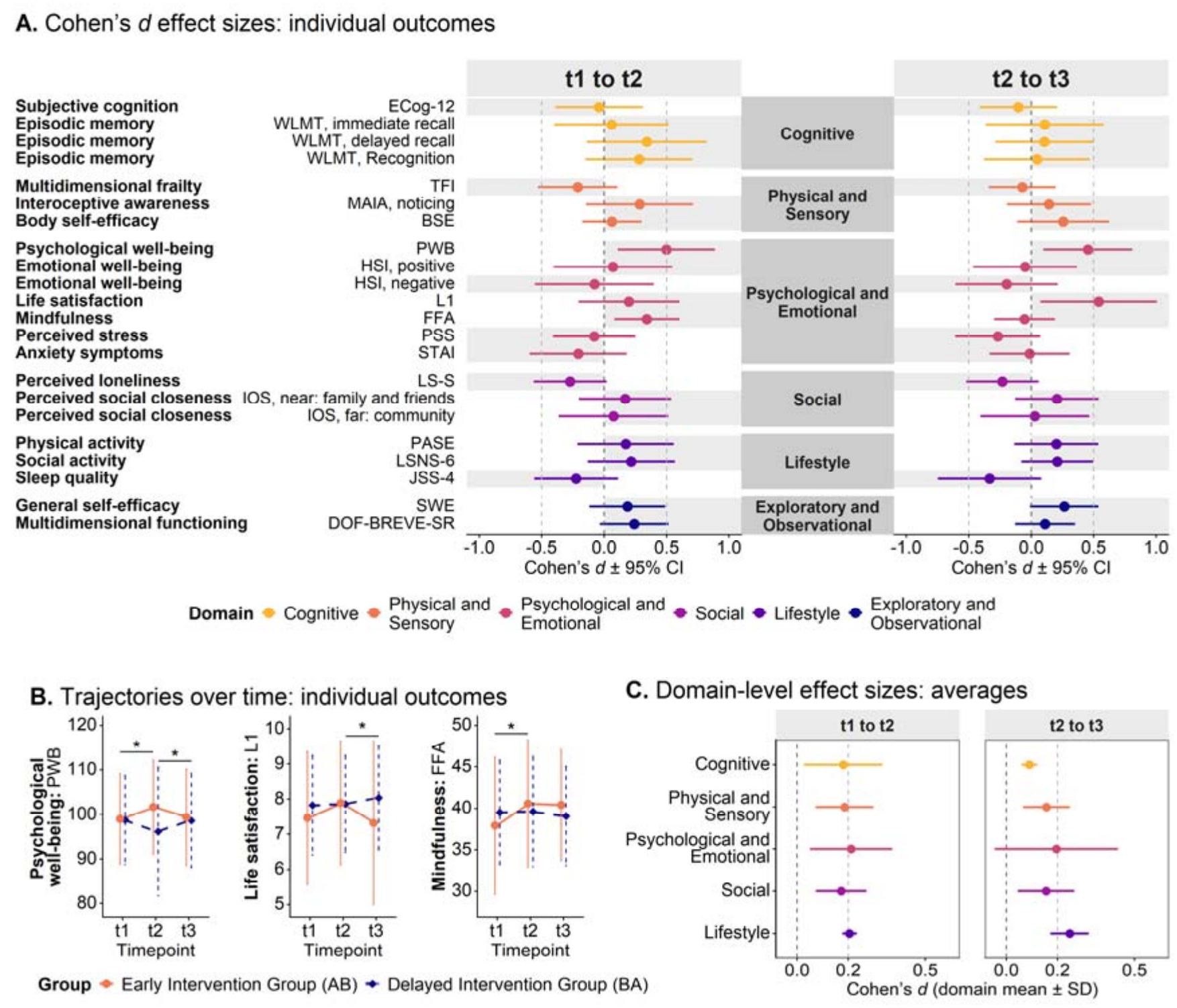
Overview of the intervention effects across secondary outcome domains. Illustration of intervention effects across outcomes domains. Assessment time points were t1 (baseline/pre-intervention), t2 (post-early intervention), and t3 (post-delayed intervention/follow-up). **A.** Effect sizes (Cohen’s d) with 95% confidence intervals (CIs) for individual outcomes, grouped by domain and shown separately for the early (t1 to t2) and delayed (t2 to t3) intervention period. Effect sizes were calculated for between-group differences in changes over time with 95% confidence intervals. Grey shading indicates the direction of favorable intervention effects for each respective period, accounting for whether higher or lower scores represent improvement. **B.** Observed trajectories of the early intervention group (AB; n = 28) and the delayed intervention group (BA; n = 29) across t1, t2, and t3 for individual outcomes with significant between-group differences in changes over time: psychological well-being (PWB), life satisfaction (L1), and mindfulness (FFA). Group means and standard deviations (SDs) are presented. Asterisks indicate significant between-group differences in the changes over time, based on linear mixed-effects models (p < 0.05, uncorrected). **C.** Descriptive summary of average intervention effects across outcome domains. For each domain, the mean and SD of direction-adjusted effect sizes (Cohen’s d) across individual outcomes is shown. Note that effect sizes were coded such that positive values indicate between-group differences favoring the intervention group for each respective period. **Key:** BSE, Body Self-Efficacy Scale; DOF-BREVE-SR, Dunphy Outcomes Framework, self-report short version; ECog-12, 12-item Everyday Cognition Scale; FFA, Freiburg Mindfulness Inventory (German: Freiburger Fragebogen zur Achtsamkeit); HSI, Heidelberg State Inventory; IOS, Inclusion of Other in the Self Scale; JSS-4, 4-item Jenkins Sleep Scale; L1, General Life Satisfaction Short Scale (German: Kurzskala zur Erfassung der Allgemeinen Lebenszufriedenheit); LSNS-6, 6-item Lubben Social Network Scale; LS-S, Loneliness Scale-SOEP, Version of the German Socio-Economic Panel Study (SOEP); MAIA-2, Multidimensional Assessment of Interoceptive Awareness, Version 2; PASE, Physical Activity Scale for the Elderly; PSS, Perceived Stress Scale; PWB, Psychological Well-Being Scale; STAI, State-Trait Anxiety Inventory; SWE, General Self-Efficacy Scale (German: Skala zur Allgemeinen Selbstwirksamkeit); TFI, Tilburg Frailty Indicator; WLMT, Word List Memory Test adapted from the Consortium to Establish a Registry for Alzheimer’s Disease (CERAD).

**Table 2.**
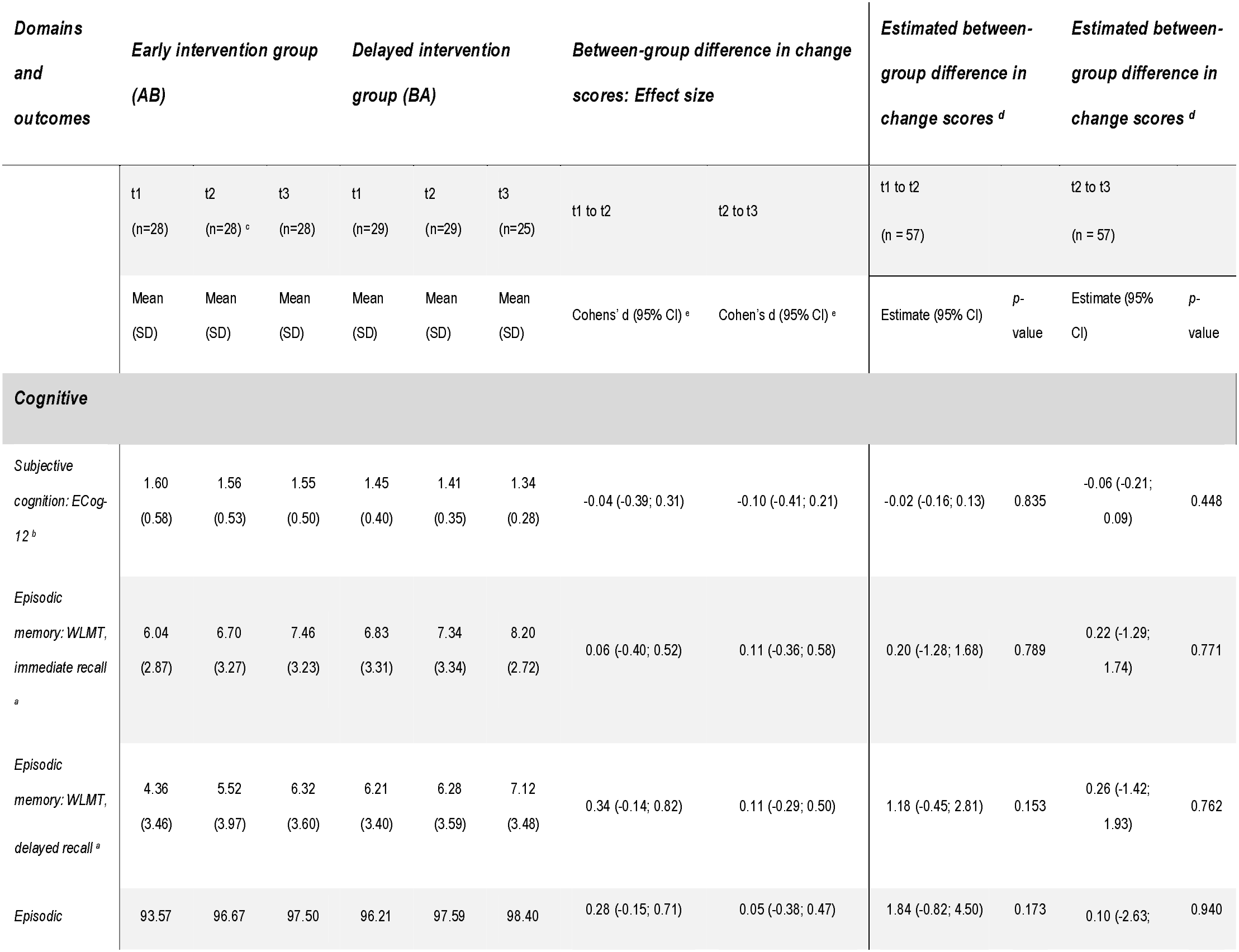
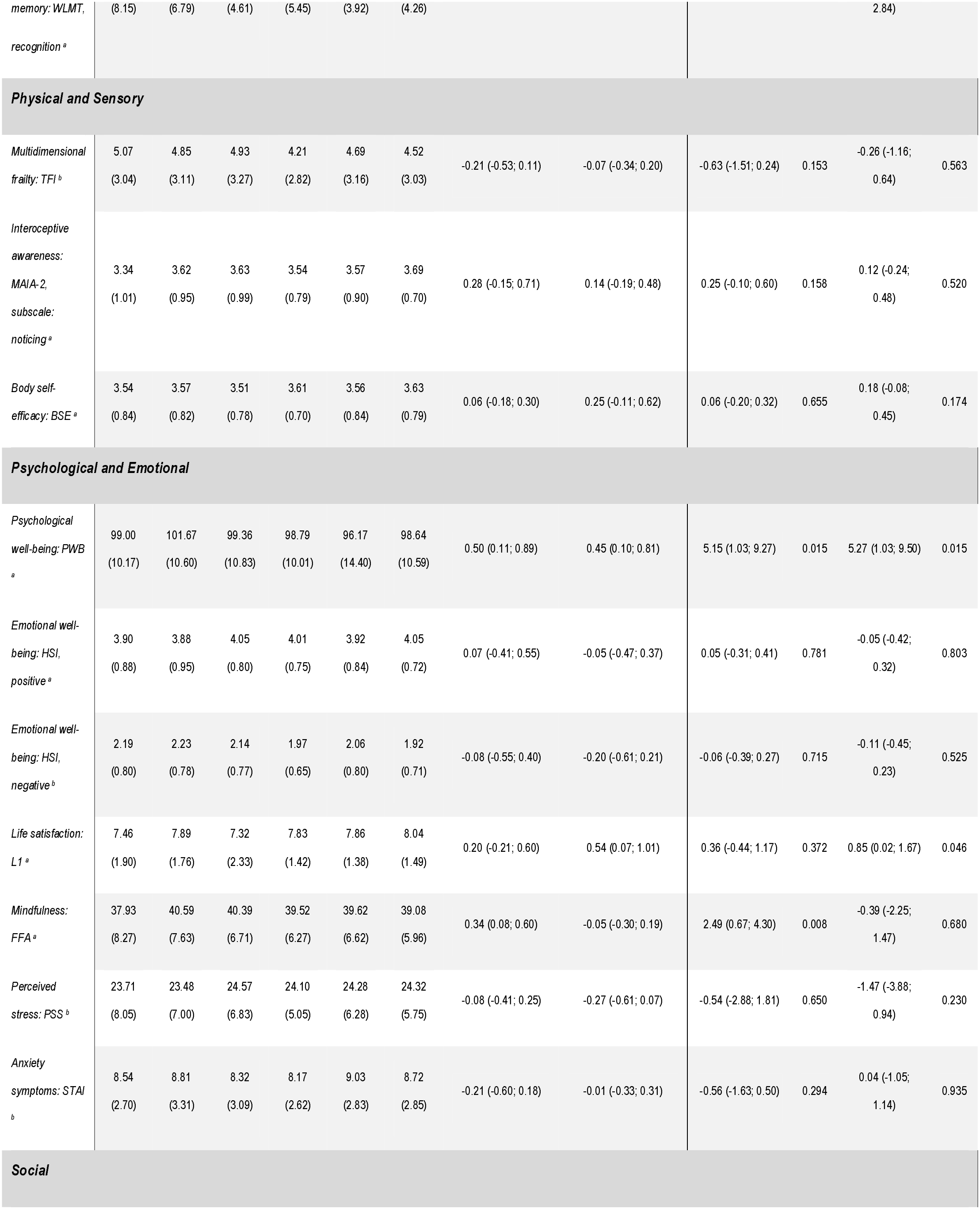
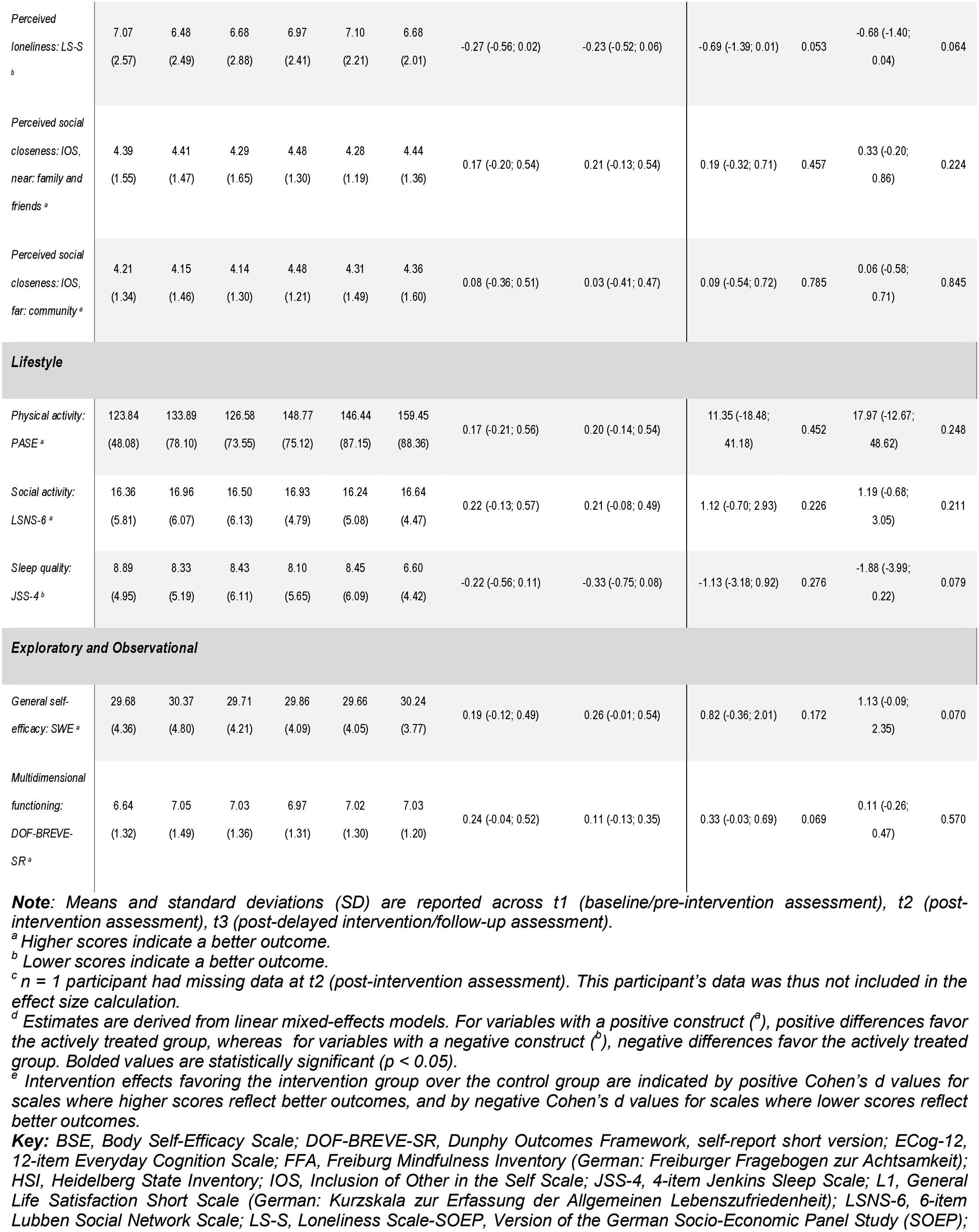
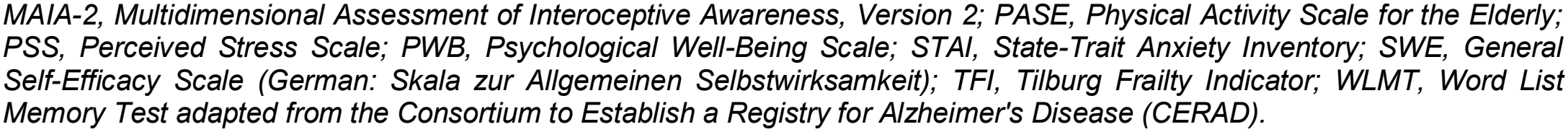
Observed scores, effect sizes, and estimated group differences of multidimensional secondary outcomes.

| ***Domains and outcomes*** | ***Early intervention group (AB)*** |  |  | ***Delayed intervention group (BA)*** |  |  | ***Between-group difference in change scores: Effect size*** |  | ***Estimated between-group difference in change scores<sup>d</sup>*** |  | ***Estimated between-group difference in change scores<sup>d</sup>*** |  |
|  | t1 (n=28) | t2 (n=28)<sup>c</sup> | t3 (n=28) | t1 (n=29) | t2 (n=29) | t3 (n=25) | t1 to t2 | t2 to t3 | t1 to t2<br>(n = 57) |  | t2 to t3<br>(n = 57) |  |
|  | Mean (SD) | Mean (SD) | Mean (SD) | Mean (SD) | Mean (SD) | Mean (SD) | Cohens’ d (95% CI)<sup>e</sup> | Cohen’s d (95% CI)<sup>e</sup> | Estimate (95% CI) | *p*-value | Estimate (95% CI) | *p*-value |
|---|---|---|---|---|---|---|---|---|---|---|---|---|
| ***Cognitive*** |  |  |  |  |  |  |  |  |  |  |  |  |
| *Subjective cognition: ECog-12<sup>b</sup>* | 1.60 (0.58) | 1.56 (0.53) | 1.55 (0.50) | 1.45 (0.40) | 1.41 (0.35) | 1.34 (0.28) | -0.04 (-0.39; 0.31) | -0.10 (-0.41; 0.21) | -0.02 (-0.16; 0.13) | 0.835 | -0.06 (-0.21; 0.09) | 0.448 |
| *Episodic memory: WLMT, immediate recall<sup>a</sup>* | 6.04 (2.87) | 6.70 (3.27) | 7.46 (3.23) | 6.83 (3.31) | 7.34 (3.34) | 8.20 (2.72) | 0.06 (-0.40; 0.52) | 0.11 (-0.36; 0.58) | 0.20 (-1.28; 1.68) | 0.789 | 0.22 (-1.29; 1.74) | 0.771 |
| *Episodic memory: WLMT, delayed recall<sup>a</sup>* | 4.36 (3.46) | 5.52 (3.97) | 6.32 (3.60) | 6.21 (3.40) | 6.28 (3.59) | 7.12 (3.48) | 0.34 (-0.14; 0.82) | 0.11 (-0.29; 0.50) | 1.18 (-0.45; 2.81) | 0.153 | 0.26 (-1.42; 1.93) | 0.762 |
| *Episodic memory: WLMT, recognition<sup>a</sup>* | 93.57 (8.15) | 96.67 (6.79) | 97.50 (4.61) | 96.21 (5.45) | 97.59 (3.92) | 98.40 (4.26) | 0.28 (-0.15; 0.71) | 0.05 (-0.38; 0.47) | 1.84 (-0.82; 4.50) | 0.173 | 0.10 (-2.63; 2.84) | 0.940 |
| ***Physical and Sensory*** |  |  |  |  |  |  |  |  |  |  |  |  |
| *Multidimensional frailty: TFI<sup>b</sup>* | 5.07 (3.04) | 4.85 (3.11) | 4.93 (3.27) | 4.21 (2.82) | 4.69 (3.16) | 4.52 (3.03) | -0.21 (-0.53; 0.11) | -0.07 (-0.34; 0.20) | -0.63 (-1.51; 0.24) | 0.153 | -0.26 (-1.16; 0.64) | 0.563 |
| *Interoceptive awareness: MAIA-2, subscale: noticing<sup>a</sup>* | 3.34 (1.01) | 3.62 (0.95) | 3.63 (0.99) | 3.54 (0.79) | 3.57 (0.90) | 3.69 (0.70) | 0.28 (-0.15; 0.71) | 0.14 (-0.19; 0.48) | 0.25 (-0.10; 0.60) | 0.158 | 0.12 (-0.24; 0.48) | 0.520 |
| *Body self-efficacy: BSE<sup>a</sup>* | 3.54 (0.84) | 3.57 (0.82) | 3.51 (0.78) | 3.61 (0.70) | 3.56 (0.84) | 3.63 (0.79) | 0.06 (-0.18; 0.30) | 0.25 (-0.11; 0.62) | 0.06 (-0.20; 0.32) | 0.655 | 0.18 (-0.08; 0.45) | 0.174 |
| ***Psychological and Emotional*** |  |  |  |  |  |  |  |  |  |  |  |  |
| *Psychological well-being: PWB<sup>a</sup>* | 99.00 (10.17) | 101.67 (10.60) | 99.36 (10.83) | 98.79 (10.01) | 96.17 (14.40) | 98.64 (10.59) | 0.50 (0.11; 0.89) | 0.45 (0.10; 0.81) | 5.15 (1.03; 9.27) | 0.015 | 5.27 (1.03; 9.50) | 0.015 |
| *Emotional well-being: HSI, positive<sup>a</sup>* | 3.90 (0.88) | 3.88 (0.95) | 4.05 (0.80) | 4.01 (0.75) | 3.92 (0.84) | 4.05 (0.72) | 0.07 (-0.41; 0.55) | -0.05 (-0.47; 0.37) | 0.05 (-0.31; 0.41) | 0.781 | -0.05 (-0.42; 0.32) | 0.803 |
| *Emotional well-being: HSI, negative<sup>b</sup>* | 2.19 (0.80) | 2.23 (0.78) | 2.14 (0.77) | 1.97 (0.65) | 2.06 (0.80) | 1.92 (0.71) | -0.08 (-0.55; 0.40) | -0.20 (-0.61; 0.21) | -0.06 (-0.39; 0.27) | 0.715 | -0.11 (-0.45; 0.23) | 0.525 |
| *Life satisfaction: L1<sup>a</sup>* | 7.46 (1.90) | 7.89 (1.76) | 7.32 (2.33) | 7.83 (1.42) | 7.86 (1.38) | 8.04 (1.49) | 0.20 (-0.21; 0.60) | 0.54 (0.07; 1.01) | 0.36 (-0.44; 1.17) | 0.372 | 0.85 (0.02; 1.67) | 0.046 |
| *Mindfulness: FFA<sup>a</sup>* | 37.93 (8.27) | 40.59 (7.63) | 40.39 (6.71) | 39.52 (6.27) | 39.62 (6.62) | 39.08 (5.96) | 0.34 (0.08; 0.60) | -0.05 (-0.30; 0.19) | 2.49 (0.67; 4.30) | 0.008 | -0.39 (-2.25; 1.47) | 0.680 |
| *Perceived stress: PSS<sup>b</sup>* | 23.71 (8.05) | 23.48 (7.00) | 24.57 (6.83) | 24.10 (5.05) | 24.28 (6.28) | 24.32 (5.75) | -0.08 (-0.41; 0.25) | -0.27 (-0.61; 0.07) | -0.54 (-2.88; 1.81) | 0.650 | -1.47 (-3.88; 0.94) | 0.230 |
| *Anxiety symptoms: STAI<sup>b</sup>* | 8.54 (2.70) | 8.81 (3.31) | 8.32 (3.09) | 8.17 (2.62) | 9.03 (2.83) | 8.72 (2.85) | -0.21 (-0.60; 0.18) | -0.01 (-0.33; 0.31) | -0.56 (-1.63; 0.50) | 0.294 | 0.04 (-1.05; 1.14) | 0.935 |
| ***Social*** |  |  |  |  |  |  |  |  |  |  |  |  |
| *Perceived loneliness: LS-S<sup>b</sup>* | 7.07 (2.57) | 6.48 (2.49) | 6.68 (2.88) | 6.97 (2.41) | 7.10 (2.21) | 6.68 (2.01) | -0.27 (-0.56; 0.02) | -0.23 (-0.52; 0.06) | -0.69 (-1.39; 0.01) | 0.053 | -0.68 (-1.40; 0.04) | 0.064 |
| *Perceived social closeness: IOS, near: family and friends<sup>a</sup>* | 4.39 (1.55) | 4.41 (1.47) | 4.29 (1.65) | 4.48 (1.30) | 4.28 (1.19) | 4.44 (1.36) | 0.17 (-0.20; 0.54) | 0.21 (-0.13; 0.54) | 0.19 (-0.32; 0.71) | 0.457 | 0.33 (-0.20; 0.86) | 0.224 |
| *Perceived social closeness: IOS, far: community<sup>a</sup>* | 4.21 (1.34) | 4.15 (1.46) | 4.14 (1.30) | 4.48 (1.21) | 4.31 (1.49) | 4.36 (1.60) | 0.08 (-0.36; 0.51) | 0.03 (-0.41; 0.47) | 0.09 (-0.54; 0.72) | 0.785 | 0.06 (-0.58; 0.71) | 0.845 |
| ***Lifestyle*** |  |  |  |  |  |  |  |  |  |  |  |  |
| *Physical activity: PASE<sup>a</sup>* | 123.84 (48.08) | 133.89 (78.10) | 126.58 (73.55) | 148.77 (75.12) | 146.44 (87.15) | 159.45 (88.36) | 0.17 (-0.21; 0.56) | 0.20 (-0.14; 0.54) | 11.35 (-18.48; 41.18) | 0.452 | 17.97 (-12.67; 48.62) | 0.248 |
| *Social activity: LSNS-6<sup>a</sup>* | 16.36 (5.81) | 16.96 (6.07) | 16.50 (6.13) | 16.93 (4.79) | 16.24 (5.08) | 16.64 (4.47) | 0.22 (-0.13; 0.57) | 0.21 (-0.08; 0.49) | 1.12 (-0.70; 2.93) | 0.226 | 1.19 (-0.68; 3.05) | 0.211 |
| *Sleep quality: JSS-4<sup>b</sup>* | 8.89 (4.95) | 8.33 (5.19) | 8.43 (6.11) | 8.10 (5.65) | 8.45 (6.09) | 6.60 (4.42) | -0.22 (-0.56; 0.11) | -0.33 (-0.75; 0.08) | -1.13 (-3.18; 0.92) | 0.276 | -1.88 (-3.99; 0.22) | 0.079 |
| ***Exploratory and Observational*** |  |  |  |  |  |  |  |  |  |  |  |  |
| *General self-efficacy: SWE<sup>a</sup>* | 29.68 (4.36) | 30.37 (4.80) | 29.71 (4.21) | 29.86 (4.09) | 29.66 (4.05) | 30.24 (3.77) | 0.19 (-0.12; 0.49) | 0.26 (-0.01; 0.54) | 0.82 (-0.36; 2.01) | 0.172 | 1.13 (-0.09; 2.35) | 0.070 |
| *Multidimensional functioning: DOF-BREVE-SR<sup>a</sup>* | 6.64 (1.32) | 7.05 (1.49) | 7.03 (1.36) | 6.97 (1.31) | 7.02 (1.30) | 7.03 (1.20) | 0.24 (-0.04; 0.52) | 0.11 (-0.13; 0.35) | 0.33 (-0.03; 0.69) | 0.069 | 0.11 (-0.26; 0.47) | 0.570 |

***Note**: Means and standard deviations (SD) are reported across t1 (baseline/pre-intervention assessment), t2 (post-intervention assessment), t3 (post-delayed intervention/follow-up assessment).*
*<sup>a</sup> Higher scores indicate a better outcome.*
*<sup>b</sup> Lower scores indicate a better outcome.*
*<sup>c</sup> n = 1 participant had missing data at t2 (post-intervention assessment). This participant’s data was thus not included in the effect size calculation.*
*<sup>d</sup> Estimates are derived from linear mixed-effects models. For variables with a positive construct (<sup>a</sup>), positive differences favor the actively treated group, whereas  for variables with a negative construct (<sup>b</sup>), negative differences favor the actively treated group. Bolded values are statistically significant (p < 0.05).*
*<sup>e</sup> Intervention effects favoring the intervention group over the control group are indicated by positive Cohen’s d values for scales where higher scores reflect better outcomes, and by negative Cohen’s d values for scales where lower scores reflect better outcomes.*
***Key:** BSE, Body Self-Efficacy Scale; DOF-BREVE-SR, Dunphy Outcomes Framework, self-report short version; ECog-12, 12-item Everyday Cognition Scale; FFA, Freiburg Mindfulness Inventory (German: Freiburger Fragebogen zur Achtsamkeit); HSI, Heidelberg State Inventory; IOS, Inclusion of Other in the Self Scale; JSS-4, 4-item Jenkins Sleep Scale; L1, General Life Satisfaction Short Scale (German: Kurzskala zur Erfassung der Allgemeinen Lebenszufriedenheit); LSNS-6, 6-item Lubben Social Network Scale; LS-S, Loneliness Scale-SOEP, Version of the German Socio-Economic Panel Study (SOEP); MAIA-2, Multidimensional Assessment of Interoceptive Awareness, Version 2; PASE, Physical Activity Scale for the Elderly; PSS, Perceived Stress Scale; PWB, Psychological Well-Being Scale; STAI, State-Trait Anxiety Inventory; SWE, General Self-Efficacy Scale (German: Skala zur Allgemeinen Selbstwirksamkeit); TFI, Tilburg Frailty Indicator; WLMT, Word List Memory Test adapted from the Consortium to Establish a Registry for Alzheimer's Disease (CERAD).*

#### 3.2.1 Cognitive outcomes

Intervention effects were generally small and confidence intervals included zero across subjective (ECog-12) and objective (WLMT) cognitive performance.

#### 3.2.2 Physical and sensory outcomes

Intervention effects were small and confidence intervals included zero across multidimensional frailty (TFI), interoceptive body awareness (MAIA-2 Noticing), and bodily self-efficacy (BSE).

#### 3.2.3 Psychological and emotional outcomes

Psychological well-being (PWB) showed consistent, approximately medium-sized intervention effects, favoring the early (*d* = 0.50; 95% CI: 0.11, 0.89) and delayed (*d* = 0.45; 95% CI: 0.10, 0.81) intervention groups. A medium-sized effect also favored the delayed intervention group for life satisfaction (L1; *d* = 0.54; 95% CI: 0.07, 1.01) and a small effect favored the early intervention group for mindfulness (FFA; *d* = 0.34; 95% CI: 0.08, 0.60). For emotional well-being (HSI), perceived stress (PSS), or anxiety (STAI), intervention effects were generally small, with confidence intervals including zero.

#### 3.2.4 Social outcomes

Small reductions in perceived loneliness (LS-S) favored the intervention across both periods, although confidence intervals included zero (early: *d* = −0.27; 95% CI: -0.56, 0.02; delayed: *d* = −0.23; 95% CI: -0.52, 0.06). Intervention effects on perceived social closeness to family and friends (IOS, near) and the broader community (IOS, far) were small, with confidence intervals including zero.

#### 3.2.5 Lifestyle outcomes

A small intervention effect on sleep quality (JSS-4) favored the delayed intervention group (*d* = −0.33; 95% CI: -0.75, 0.08). Intervention effects on physical activity (PASE) and social activity (LSNS-6) were small, with confidence intervals including zero.

#### 3.2.6 Exploratory and observational outcomes

Small intervention effects favored the delayed intervention group for general self-efficacy (SWE; *d* = 0.26; 95% CI: -0.01, 0.54) and the early intervention group for multidimensional functioning (DOF-BREVE-SR; *d* = 0.24; 95% CI: -0.04, 0.52). Confidence intervals included zero for both outcomes.

### 3.3 Results of the monitoring and evaluation survey

#### 3.3.1 Weekly monitoring and program evaluation

Detailed results of the weekly monitoring and closed-ended survey questions are provided in the Supplementary Material (**Tables S4 and S5**). Descriptive analysis of the weekly monitoring (*n* = 52 at first assessment) showed high and stable subjective well-being and an observed increase in satisfaction over the six week period.

Post-intervention evaluation (*n* = 48) showed high satisfaction with the overall program, with 87.5% of participants being satisfied (*n* = 22, 45.8%) or very satisfied (*n* = 20, 41.7%). Satisfaction with technical implementation was high, with participants reporting being very satisfied with the live-streamed format (very satisfied: *n* = 40, 83.3%), technical support (very satisfied: *n* = 43, 89.6%), and video quality (very satisfied: *n* = 44, 91.7%) and audio quality (very satisfied: *n* = 37, 77.1%). Participants positively rated the program structure (strongly agreed: *n* = 25, 52.1%) and ease of performing activities (strongly agreed: *n* = 38, 79.2%), and expressed interest in future participation (strongly agreed: *n* = 29, 60.4%). Preferences regarding session frequency, group size, and program duration largely aligned with the existing format.

#### 3.3.2 Qualitative survey responses

Qualitative findings from the six open-ended evaluation questions are summarized below, with thematic categories and illustrative quotations provided in the Supplementary Material (**Table S6**). Participants valued the program structure, multimodal activities, guidance, and facilitators. Less favorable program aspects reported by participants included session timing and frequency, limited clarity of program aims and benefits, and specific activities or guidance. Suggested program refinements included clearer communication of program aims and benefits, more opportunities for social interaction, and further expansion of activity content. Reasons for recommending the program included perceived benefits for well-being, opportunities for social interaction, and accessibility of the online format. Technical difficulties related to access, connectivity, and device settings were infrequently reported and generally resolved with technical support.

Thematic categories and illustrative quotations on perceived changes in everyday life (Question 5) are selectively provided in **Table 3**. Perceived benefits in everyday life spanned cognitive, physical, sensory, psychological and emotional, as well as social domains, complementing the multidimensional pattern shown in **Figure 2C**. More specifically, participants described improved cognitive abilities, enhanced emotional well-being, greater body awareness, as well as increased engagement in music, dance, and movement and the formation of new social contacts.

**Table 3.**
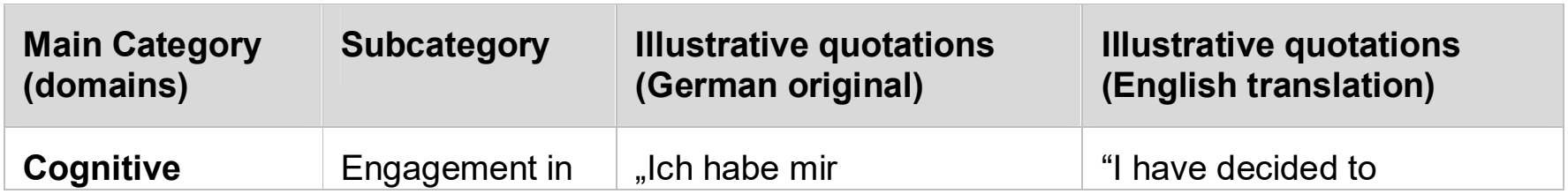
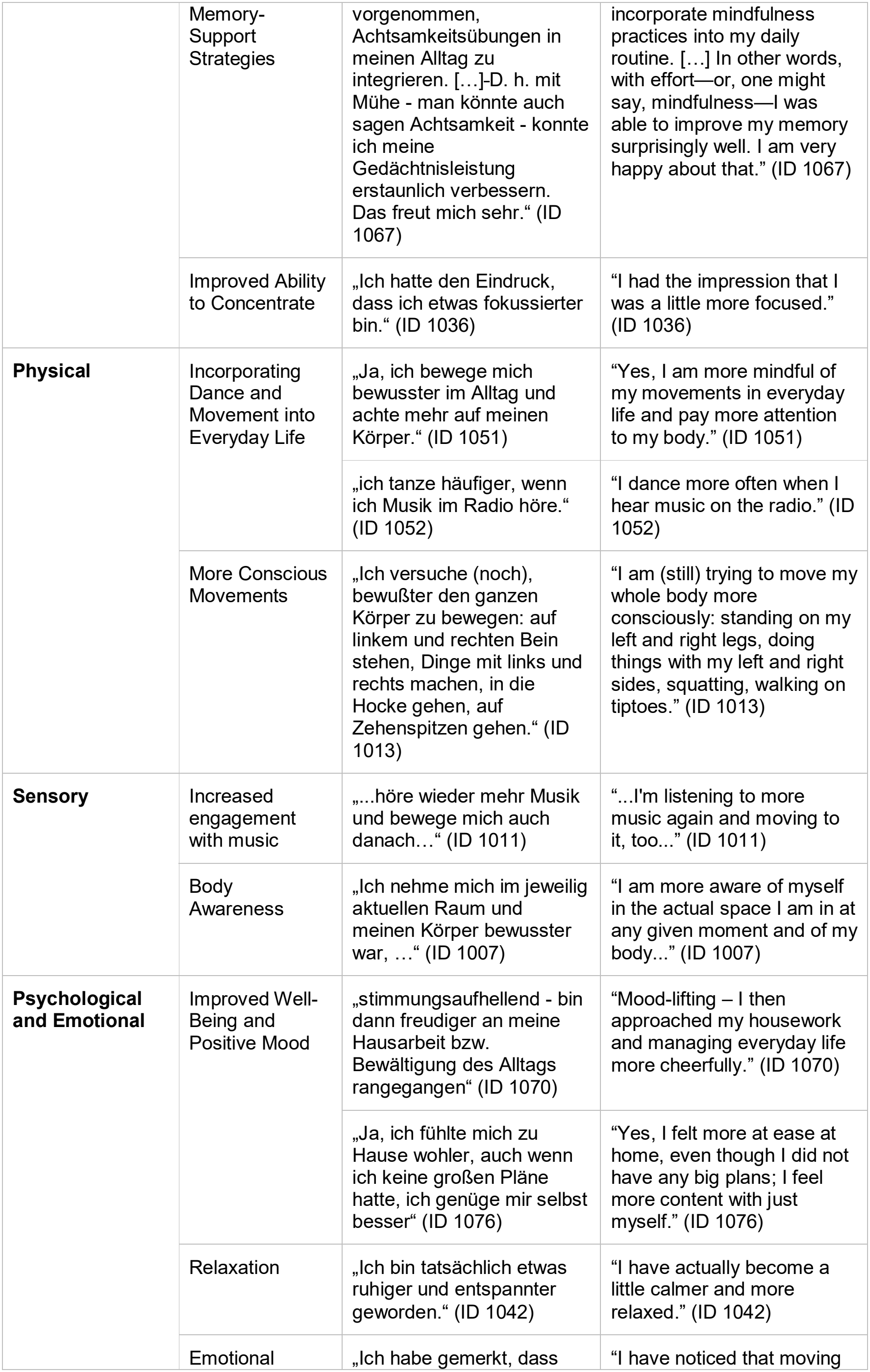
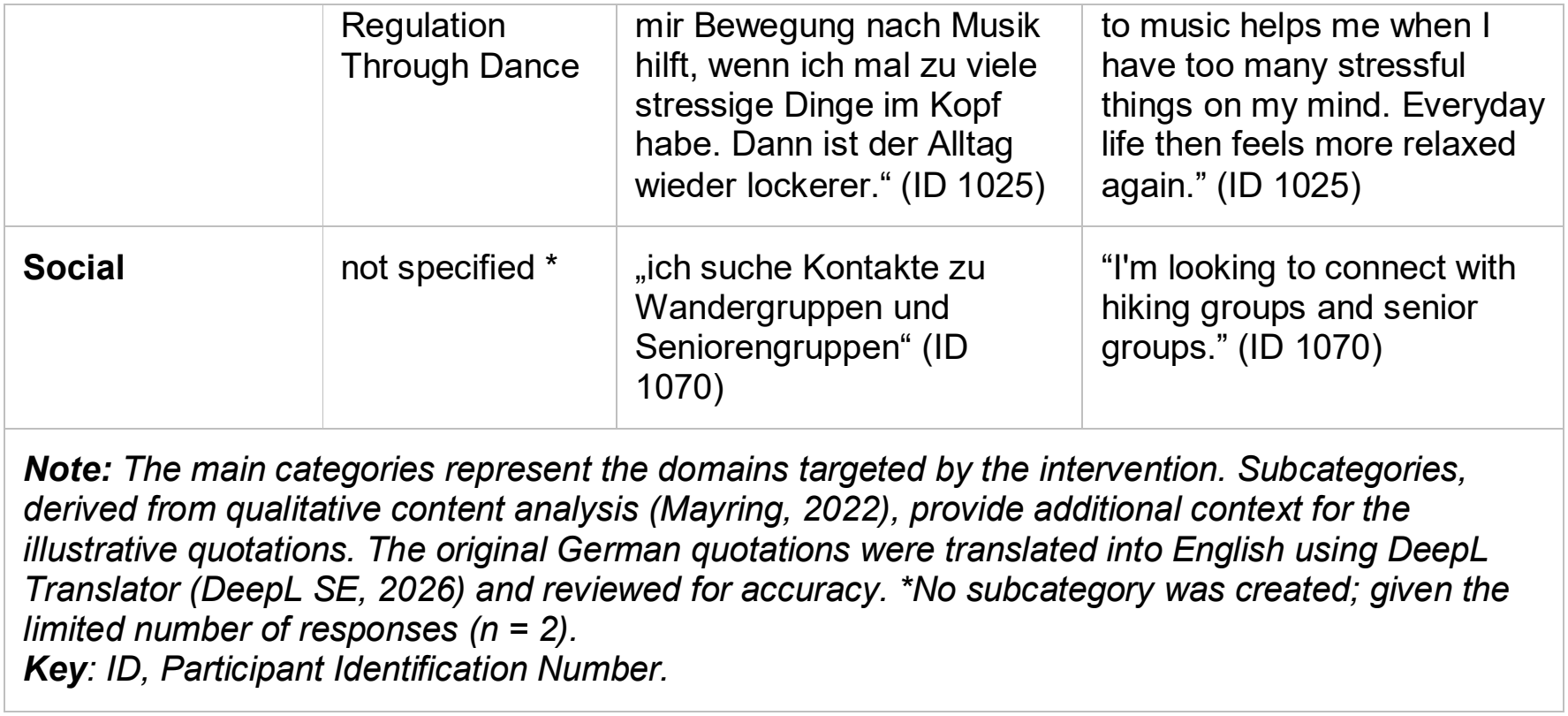
Illustrative participant quotations on perceived benefits and behavioural changes in everyday life across five domains.

| **Main Category (domains)** | **Subcategory** | **Illustrative quotations (German original)** | **Illustrative quotations (English translation)** |
|---|---|---|---|
| **Cognitive** | Engagement in Memory-Support Strategies | „Ich habe mir vorgenommen, Achtsamkeitsübungen in meinen Alltag zu integrieren. […]-D. h. mit Mühe - man könnte auch sagen Achtsamkeit - konnte ich meine Gedächtnisleistung erstaunlich verbessern. Das freut mich sehr.“ (ID 1067) | “I have decided to incorporate mindfulness practices into my daily routine. […] In other words, with effort—or, one might say, mindfulness—I was able to improve my memory surprisingly well. I am very happy about that.” (ID 1067) |
|  | Improved Ability to Concentrate | „Ich hatte den Eindruck, dass ich etwas fokussierter bin.“ (ID 1036) | “I had the impression that I was a little more focused.” (ID 1036) |
| **Physical** | Incorporating Dance and Movement into Everyday Life | „Ja, ich bewege mich bewusster im Alltag und achte mehr auf meinen Körper.“ (ID 1051) | “Yes, I am more mindful of my movements in everyday life and pay more attention to my body.” (ID 1051) |
|  |  | „ich tanze häufiger, wenn ich Musik im Radio höre.“ (ID 1052) | “I dance more often when I hear music on the radio.” (ID 1052) |
|  | More Conscious Movements | „Ich versuche (noch), bewußter den ganzen Körper zu bewegen: auf linkem und rechten Bein stehen, Dinge mit links und rechts machen, in die Hocke gehen, auf Zehenspitzen gehen.“ (ID 1013) | “I am (still) trying to move my whole body more consciously: standing on my left and right legs, doing things with my left and right sides, squatting, walking on tiptoes.” (ID 1013) |
| **Sensory** | Increased engagement with music | „...höre wieder mehr Musik und bewege mich auch danach…“ (ID 1011) | “...I'm listening to more music again and moving to it, too...” (ID 1011) |
|  | Body Awareness | „Ich nehme mich im jeweilig aktuellen Raum und meinen Körper bewusster war, …“ (ID 1007) | “I am more aware of myself in the actual space I am in at any given moment and of my body...” (ID 1007) |
| **Psychological and Emotional** | Improved Well-Being and Positive Mood | „stimmungsaufhellend - bin dann freudiger an meine Hausarbeit bzw. Bewältigung des Alltags rangegangen“ (ID 1070) | “Mood-lifting – I then approached my housework and managing everyday life more cheerfully.” (ID 1070) |
|  |  | „Ja, ich fühlte mich zu Hause wohler, auch wenn ich keine großen Pläne hatte, ich genüge mir selbst besser“ (ID 1076) | “Yes, I felt more at ease at home, even though I did not have any big plans; I feel more content with just myself.” (ID 1076) |
|  | Relaxation | „Ich bin tatsächlich etwas ruhiger und entspannter geworden.“ (ID 1042) | “I have actually become a little calmer and more relaxed.” (ID 1042) |
|  | Emotional Regulation Through Dance | „Ich habe gemerkt, dass mir Bewegung nach Musik hilft, wenn ich mal zu viele stressige Dinge im Kopf habe. Dann ist der Alltag wieder lockerer.“ (ID 1025) | “I have noticed that moving to music helps me when I have too many stressful things on my mind. Everyday life then feels more relaxed again.” (ID 1025) |
| **Social** | not specified * | „ich suche Kontakte zu Wandergruppen und Seniorengruppen“ (ID 1070) | “I'm looking to connect with hiking groups and senior groups.” (ID 1070) |

***Note:*** *The main categories represent the domains targeted by the intervention. Subcategories, derived from qualitative content analysis (Mayring, 2022), provide additional context for the illustrative quotations. The original German quotations were translated into English using DeepL Translator (DeepL SE, 2026) and reviewed for accuracy. \*No subcategory was created; given the limited number of responses (n = 2).*
***Key****: ID, Participant Identification Number.*

## 4 Discussion

The present secondary analysis of the *REMIND*er pilot randomized controlled study investigated the effects of a six-week online multimodal arts- and mindfulness-based group intervention on multidimensional health and well-being outcomes in cognitively unimpaired older adults. Medium-sized between-group effects on psychological well-being favored the intervention during both intervention periods, with additional favorable effects on life satisfaction and mindfulness during individual periods. Effects across other outcomes were generally small, with confidence intervals including zero. Small reductions in loneliness consistently favored the intervention across both periods. Qualitative responses complemented the quantitative findings by indicating perceived multidimensional benefits in everyday life. The online multimodal mind–body group could promote positive psychological functioning, in particular psychological well-being, in later life.

Psychological well-being emerged as the most consistently responsive outcome. Together with favorable effects on mindfulness and life satisfaction, the present findings suggest that *REMIND*er may particularly support positive psychological functioning. Psychological and social well-being (Kim et al., 2021) as well as mindfulness (Klimecki et al., 2019) are increasingly recognized as important factors in healthy and resilient aging. Our findings align with previous evidence of psychological and social benefits in response to dance-based interventions in older adults (Podolski et al., 2023), including improvements in psychological well-being, life satisfaction, positive affect, and reductions in loneliness (Alves, 2013; Cruz-Ferreira et al., 2015; Das Gecim & Ustun, 2026; Rosado et al., 2026). However, studies comprehensively assessing multiple outcome domains remain limited (Fonseca et al., 2025; Podolski et al., 2023). Importantly, the observed effects were not accompanied by comparable effects on perceived stress, anxiety, or health-related well-being assessed using the SF-12 (Stamer et al., 2026). This distinction underscores the value of assessing positive psychological functioning alongside measures of psychological distress and health-related well-being in interventions promoting healthy aging (Marchant et al., 2026; Marseille et al., 2026).

Our findings are relevant to emerging dementia prevention frameworks that recognize psychological, social, and mental health factors as potential contributors to brain health and resilience (Livingston et al., 2024; Marchant et al., 2026; Rodriguez et al., 2025). Our previous randomized controlled studies of mindfulness-based interventions in older adults have demonstrated benefits for self-compassion, socioemotional functioning, anxiety, and perceived loneliness (Chételat et al., 2022; D’elia et al., 2024; Hähnel et al., 2025; Marchant et al., 2021), although effects on overall psychological well-being were less consistent (Schlosser, Demnitz-King, et al., 2023; Schlosser, Klimecki, et al., 2023). *REMIND*er and similar programs (Barnes et al., 2015; Shim et al., 2024) may offer approaches to promote psychological well-being in older adults, through the simultaneous integration of music, dance moment, and mindfulness with interactive social experiences.

The qualitative findings complement the quantitative results, particularly within the psychological and emotional domains. Participants further described multiple perceived benefits across cognitive, physical, sensory, and social domains, despite generally small and uncertain quantitative effects. Small reductions in loneliness consistently favored the intervention across both periods, although confidence intervals included zero, suggesting possible but uncertain benefits for social well-being. The broader pattern of perceived benefits may reflect changes in everyday experiences and behaviours not fully captured by standardized outcome measures. Nevertheless, expectancy effects and selective reporting of positive experiences cannot be excluded. Together, the present findings underscore the value of integrating quantitative and qualitative approaches to better characterize the multidimensional responses to arts- and mindfulness-based group interventions.

Beyond these preliminary findings, the evaluation survey showed high satisfaction with the program and its technical implementation, including the accessibility and usability of the digital format, program structure, and ease of participation. Participants valued the multimodal activities, professional guidance, and opportunities for social interaction and expressed considerable interest in future participation, supporting further development and larger-scale evaluation of the intervention. In particular, greater opportunities for social interaction, clearer communication of program aims and benefits, and expansion of activity content may strengthen participant engagement.

From a broader perspective, *REMIND*er addresses a major challenge in translating multimodal mind–body group interventions into accessible formats for older adults. The live-streamed, home-based group format combines professional guidance with real-time social interaction and may facilitate participation among older adults in underserved and rural communities. The structured intervention manual, certified facilitators, and standardized delivery procedures (Wirth et al., 2025; Stamer et al., 2026) provide a foundation for wider implementation beyond specialized clinical and community settings. Emerging evidence from similar remotely delivered interventions supports their feasibility, acceptability, and efficacy of such approaches in older adults, including those with clinical symptoms (Barnes et al., 2024; Hewston et al., 2026; Li et al., 2022; Liu et al., 2026; Seidler et al., 2017; Shim et al., 2024). However, real-world scalability, cost-effectiveness, and equitable access, particularly among older adults with limited digital resources or literacy, require further systematic evaluation (Seifert et al., 2021).

Remotely delivered arts- and mindfulness-based group interventions, such as *REMIND*er, may complement established scalable, multidomain dementia-prevention strategies (Kivipelto et al., 2020). This is consistent with growing interest in these approaches to health promotion and disease prevention (Klimecki et al., 2019; Lutz et al., 2021; Sajnani et al., 2026). Evidence linking positive psychological characteristics, including psychological well-being, to cognitive functioning and dementia risk supports the investigation of multidimensional psychological constructs as potential early intervention targets for healthy cognitive aging (Bell et al., 2022; Marchant et al., 2026). The remote delivery format may offer scalable opportunities to extend principles of multimodal environmental enrichment into home and community settings (Kempermann, 2019; Wirth et al., 2025).

The next step is to move beyond feasibility and exploratory outcome assessments towards adequately powered, longer-term trials in older adults with elevated dementia risk and/or unmet psychosocial needs (Jessen et al., 2020; Livingston et al., 2024). The real-time, interactive social components of *REMIND*er should be further strengthened in future studies given the importance of social connectedness for healthy aging and dementia prevention (Holt-Lunstad, 2022; Livingston et al., 2024). Future studies should establish intervention efficacy and determine the sustainability and clinical relevance of psychosocial benefits, assess cognitive and brain-health outcomes, and investigate underlying psychological and biological mechanisms and therapeutic factors (De Witte et al., 2021). Evaluating intervention dose, individual responsiveness, and personalized or adaptive delivery may further improve active engagement and effectiveness (Nahum-Shani et al., 2018).

Ultimately, it remains to be established whether and how improvements in positive psychological functioning will translate into sustained cognitive and brain-health benefits. This will be critical to determine the contribution of arts- and mindfulness-based group interventions to scalable dementia prevention approaches.

### 4.1 Strengths and limitations

The randomized delayed-intervention design and assessment of multidimensional outcomes represent important strengths of this study. The integration of quantitative and qualitative findings further provides complementary perspectives on intervention-related changes. This pilot study was not powered for individual secondary outcomes. In accordance with recommendations for randomized pilot trials (Eldridge et al., 2016), the observed effect estimates should therefore be interpreted as exploratory and hypothesis-generating rather than as evidence of intervention efficacy. The as-treated analysis may have introduced selection bias, and potential carryover effects may have influenced between-group comparisons during the second intervention period. The short intervention duration and absence of long-term follow-up preclude conclusions about sustained benefits. Moreover, the lack of an active control condition and reliance on predominantly self-reported outcomes limit causal interpretation of intervention-specific effects. Finally, the predominantly female, highly educated, and digitally capable sample restricts generalizability to more diverse and vulnerable populations. Larger confirmatory trials with more diverse samples are therefore required.

### 4.2 Conclusion

The *REMIND*er pilot randomized controlled study provides preliminary evidence that a brief, fully remote arts- and mindfulness-based group intervention may promote positive psychological functioning, particularly psychological well-being, in older adults. Complementary qualitative findings suggest perceived benefits across multiple domains of everyday life. Larger, longer-term trials are needed to confirm these findings and establish whether the benefits are sustained and contribute to cognitive resilience, brain health, and dementia prevention.

## Data Availability

De-identified individual participant data (IPD) and statistical codes used for analysis and related study materials are available from the corresponding author upon reasonable request by a qualified scientist. Access is subject to appropriate data sharing agreements and compliance with ethical approvals to protect participant confidentiality.

## 5 Acknowledgments

We are very grateful to Clara Cornaro (qualified dance/movement therapist, and research associate, Alanus University for Arts and Social Sciences, Bonn, Germany and Network Aging Research, Heidelberg University, Heidelberg, Germany), Manuela Tobias (qualified psychologist and mindfulness as well as yoga teacher, Vienna, Austria), and Angela Nicotra (qualified dance/movement therapist, Berlin, Germany) for implementing the intervention, as well as for their valuable expertise and exceptional commitment in the study. In particular, we thank C.C. and M.T. for their dedicated work as *REMIND*er facilitators and A.N. for her professional supervision of the facilitators. We further thank Hanna Boscheck, Sinaida Kirindasov, Amina Leib, Annemarie Maßalsky, and Matteo Antoniol (all DZNE Dresden, Dresden, Germany) for their support with study documentation and conduct, database management, data preparation and/or manuscript preparation. Finally, we are grateful to all volunteers of the *REMIND*er study for their time and engagement.

## 6 Declarations

## 6.1 Ethics approval and participant consent statement

All study procedures were approved by the local Ethics Committee of the Technische Universität Dresden, Dresden, Germany (SR-EK-477112023, date of first approval: April 2, 2024). All study procedures were carried out in compliance with the Declaration of Helsinki. Changes and additions to the study protocol were submitted to the Ethics Committee of the Technische Universität Dresden as an amendment for review and approval (SR-EK-477112023_1, date of approval: November 29, 2024). All participants provided written informed consent. Participants received a voucher as compensation for their participation in the study.

## 6.2 Clinical trial registration

ClinicalTrials.gov (Identifier: NCT06530277) on July 27, 2024 (https://clinicaltrials.gov/study/NCT06530277).

## 6.5 Authors’ contributions

Conceptualization and methodology: M.W., S.S., S.K., O.K.; Investigation including data collection: M.W., S.S., K.P.R., A.L.D., O.K.; Project administration: M.W., S.S., K.P.R.; Supervision and funding acquisition: M.W., O.K.; Formal analysis and data curation: S.S., K.P.R., A.L.D., P.B., R.M., M.L., M.W.; Writing – Original Draft: S.S., K.P.R., P.B., O.B., A.L.D., M.L., O.K., M.W.; Writing – Review & Editing: all authors

## References

Alves, H. (2013). Dancing and the aging brain: The effects of a 4-month ballroom dance intervention on the cognition of healthy older adults. University of Illinois at Urbana-Champaign.

Baker, L. D., Espeland, M. A., Whitmer, R. A., Snyder, H. M., Leng, X., Lovato, L., Papp, K. V., Yu, M., Kivipelto, M., Alexander, A. S., Antkowiak, S., Cleveland, M., Day, C., Elbein, R., Tomaszewski Farias, S., Felton, D., Garcia, K. R., Gitelman, D. R., Graef, S., … Carrillo, M. C. (2025). Structured vs Self-Guided Multidomain Lifestyle Interventions for Global Cognitive Function: The US POINTER Randomized Clinical Trial. JAMA, 334(8), 681. 10.1001/jama.2025.12923

Barnes, D. E., Jiang, F., Benjamin, C., Lee, J. A., Sudore, R. L., Mehling, W. E., Chesney, M. A., Chao, L. L., & Nicosia, F. M. (2024). Livestream, group movement program for people living with cognitive impairment and care partners: A randomized clinical trial. Alzheimer’s and Dementia: Translational Research and Clinical Interventions, 10(2). 10.1002/trc2.12467

Barnes, D. E., Mehling, W., Wu, E., Beristianos, M., Yaffe, K., Skultety, K., & Chesney, M. A. (2015). Preventing Loss of Independence through Exercise (PLIÉ): A Pilot Clinical Trial in Older Adults with Dementia. PLOS ONE, 10(2), e0113367. 10.1371/journal.pone.0113367

Basso, J. C., Satyal, M. K., & Rugh, R. (2021). Dance on the Brain: Enhancing Intra- and Inter-Brain Synchrony. Frontiers in Human Neuroscience, 14, 584312. 10.3389/fnhum.2020.584312

Bates, D., Mächler, M., Bolker, B., & Walker, S. (2015). Fitting Linear Mixed-Effects Models Using **lme4**. Journal of Statistical Software, 67(1). 10.18637/jss.v067.i01

Bell, G., Singham, T., Saunders, R., John, A., & Stott, J. (2022). Positive Psychological Constructs and Association with Reduced Risk of Mild Cognitive Impairment and Dementia in Older Adults: A Systematic Review and Meta-Analysis. Ageing Research Reviews, 77(December 2021), 101594. 10.1016/j.arr.2022.101594

Brähler, E., Mühlan, H., Albani, C., & Schmidt, S. (2007). Teststatistische Prüfung und Normierung der deutschen Versionen des EUROHIS-QOL Lebensqualität-Index und des WHO-5 Wohlbefindens-Index. Diagnostica, 53(2), 83–96. 10.1026/0012-1924.53.2.83

Brodaty, H., Chau, T., Heffernan, M., Ginige, J. A., Andrews, G., Millard, M., Sachdev, P. S., Anstey, K. J., Lautenschlager, N. T., McNeil, J. J., Jorm, L., Kochan, N. A., Maeder, A., Welberry, H., San Jose, J. C., Briggs, N. E., Popovic, G., Mavros, Y., Almendrales Rangel, C., … Valenzuela, M. (2025). An online multidomain lifestyle intervention to prevent cognitive decline in at-risk older adults: A randomized controlled trial. Nature Medicine, 31(2), 565–573. 10.1038/s41591-024-03351-6

Chételat, G., Lutz, A., Klimecki, O., Frison, E., Asselineau, J., Schlosser, M., Arenaza-Urquijo, E. M., Mézenge, F., Kuhn, E., Moulinet, I., Touron, E., Dautricourt, S., André, C., Palix, C., Ourry, V., Felisatti, F., Gonneaud, J., Landeau, B., Rauchs, G., … Wirth, M. (2022). Effect of an 18-Month Meditation Training on Regional Brain Volume and Perfusion in Older Adults: The Age-Well Randomized Clinical Trial. JAMA Neurology, 79(11), 1165. 10.1001/jamaneurol.2022.3185

Chmitorz, A., Wenzel, M., Stieglitz, R.-D., Kunzler, A., Bagusat, C., Helmreich, I., Gerlicher, A., Kampa, M., Kubiak, T., Kalisch, R., Lieb, K., & Tüscher, O. (2018). Population-based validation of a German version of the Brief Resilience Scale. PLOS ONE, 13(2), e0192761. 10.1371/journal.pone.0192761

Cohen, J. (1988). *Statistical Power Analysis for the Behavioral Sciences* (2nd ed.). Routledge. 10.4324/9780203771587

Cornaro, C., & Koch, S. C. (2024). Dance movement therapy and dance interventions for people living with dementia: A PRISMA scoping review on health and well-being outcomes, assessments, and interventions. GMS Journal of Arts Therapies 2024(Vol. 6). 10.3205/jat000039

Crivelli, L., Suemoto, C. K., Sosa, A. L., Lopera, F., Aguillón, D., Allegri, R. F., Nitrini, R., Calandri, I. L., Velilla-Jiménez, L., Yassuda, M. S., Acosta-Baena, N., Salinas, R. M., Charamelo, A., Derio, C. D., Acosta, D. M., León-Salas, J. M., Duque-Peñailillo, L., Cusicanqui, M. I., Custodio, N., … Contreras, V. (2026). Multidomain lifestyle intervention for the prevention of cognitive decline in at-risk older adults in Latin America (LatAm-FINGERS): A single-blind, multicentre, randomised controlled trial. The Lancet, 408(10553), 417–429. 10.1016/S0140-6736(26)01278-X

Cruz-Ferreira, A., Marmeleira, J., Formigo, A., Gomes, D., & Fernandes, J. (2015). Creative Dance Improves Physical Fitness and Life Satisfaction in Older Women. Research on Aging, 37(8), 837–855. 10.1177/0164027514568103

Das Gecim, G. Y., & Ustun, G. (2026). The effect of dance movement therapy and walking interventions on loneliness and self-neglect in older people aged 65 and over: A randomized controlled trial. BMC Geriatrics, 26(1), 228. 10.1186/s12877-026-07014-8

De Witte, M., Orkibi, H., Zarate, R., Karkou, V., Sajnani, N., Malhotra, B., Ho, R. T. H., Kaimal, G., Baker, F. A., & Koch, S. C. (2021). From Therapeutic Factors to Mechanisms of Change in the Creative Arts Therapies: A Scoping Review. Frontiers in Psychology, 12, 678397. 10.3389/fpsyg.2021.678397

DeepL SE. (2026). DeepL Translator. https://www.deepl.com/de/translator

D’elia, Y., Whitfield, T., Schlosser, M., Lutz, A., Barnhofer, T., Chételat, G., Marchant, N. L., Gonneaud, J., & Klimecki, O. (2024). Impact of mindfulness-based and health self-management interventions on mindfulness, self-compassion, and physical activity in older adults with subjective cognitive decline: A secondary analysis of the SCD-Well randomized controlled trial. *Alzheimer’s and Dementia: Diagnosis*, Assessment and Disease Monitoring, 16(1), 1–12. 10.1002/dad2.12558

Demnitz-King, H., Adeleke, M., Barber, J. A., Poppe, M., Budgett, J., Alberts, S., Duffy, L., Minihane, A.-M., Gillings, R., Chapman, H., Espinoza Jeraldo, R. I., Kelsey, O., Muralidhar, M., Zabihi, S., Aguirre, E., Bass, N., Betz, A., Brodaty, H., Burton, A., … Cooper, C. (2025). Remote, lower-intensity, multidomain lifestyle intervention for subjective cognitive decline or mild cognitive impairment (APPLE-Tree): A multicentre, single-masked, randomised controlled trial. The Lancet Healthy Longevity, 6(10), 100777. 10.1016/j.lanhl.2025.100777

Dhami, P., Moreno, S., & DeSouza, J. F. X. (2015). New framework for rehabilitation â€“ fusion of cognitive and physical rehabilitation: The hope for dancing. Frontiers in Psychology, 5. 10.3389/fpsyg.2014.01478

Dzwiza-Ohlsen, E. N., & Kempermann, G. (2023). The embodied mind in motion: A neuroscientific and philosophical perspective on prevention and therapy of dementia. Frontiers in Psychology, 14, 1174424. 10.3389/fpsyg.2023.1174424

Eldridge, S. M., Chan, C. L., Campbell, M. J., Bond, C. M., Hopewell, S., Thabane, L., & Lancaster, G. A. (2016). CONSORT 2010 statement: Extension to randomised pilot and feasibility trials. *BMJ*, i5239. 10.1136/bmj.i5239

Fonseca, I., Rueda, M., & Cabanzo, C. (2025). The effect of dance interventions on well-being dimensions in older adults: A systematic review. Frontiers in Sports and Active Living, 7, 1594754. 10.3389/fspor.2025.1594754

Foster Vander Elst, O., Foster, N. H. D., Vuust, P., Keller, P. E., & Kringelbach, M. L. (2023). The Neuroscience of Dance: A Conceptual Framework and Systematic Review. Neuroscience & Biobehavioral Reviews, 150, 105197. 10.1016/j.neubiorev.2023.105197

Fratiglioni, L., Marseglia, A., & Dekhtyar, S. (2020). Ageing without dementia: Can stimulating psychosocial and lifestyle experiences make a difference? The Lancet Neurology, 19(6), 533–543. 10.1016/S1474-4422(20)30039-9

Gauggel, S., & Birkner, B. (1999). Validität und Reliabilität einer deutschen Version der Geriatrischen Depressionsskala (GDS). Zeitschrift für Klinische Psychologie und Psychotherapie, 28(1), 18–27. 10.1026//0084-5345.28.1.18

Hackney, P. (2003). Making Connections: Total Body Integration Through Bartenieff Fundamentals. Routledge. 10.4324/9780203214299

Hähnel, F., Lutz, A., Chetelat, G., Gonneaud, J., Kanske, P., & Klimecki, O. (2025). Meditation training and non-native language training both reduce older adults loneliness in the age-well randomized controlled trial. Scientific Reports, 15(1), 33332. 10.1038/s41598-025-21058-7

Harrison, E. C., Haussler, A. M., Tueth, L. E., Baudendistel, S. T., & Earhart, G. M. (2024). Graceful gait: Virtual ballet classes improve mobility and reduce falls more than wellness classes for older women. Frontiers in Aging Neuroscience, 16, 1289368. 10.3389/fnagi.2024.1289368

Hewston, P., Kennedy, C. C., Borhan, S., Merom, D., Santaguida, P., Ioannidis, G., Marr, S., Santesso, N., Thabane, L., Bray, S., & Papaioannou, A. (2021). Effects of dance on cognitive function in older adults: A systematic review and meta-analysis. Age and Ageing, 50(4), 1084–1092. 10.1093/ageing/afaa270

Hewston, P., Marr, C., Dashti, A., Ioannidis, G., Kennedy, C. C., Hladysh, G., St Onge, J., Marr, S., Bray, S. R., Noseworthy, M., Thabane, L., & Papaioannou, A. (2026). Virtual GERAS DANcing for Cognition Exercise (DANCE) for older adults at home: A randomized feasibility trial. Pilot and Feasibility Studies, 12(1), 110. 10.1186/s40814-026-01851-5

Holt-Lunstad, J. (2022). Social Connection as a Public Health Issue: The Evidence and a Systemic Framework for Prioritizing the “Social” in Social Determinants of Health. Annual Review of Public Health, 43(1), 193–213. 10.1146/annurev-publhealth-052020-110732

Jaldin, M. A., Balbim, G. M., Pinto, J., Negrete, M., Motl, R. W., Bustamante, E. E., Aguiñaga, S., Kaushal, N., Castillo, C., Khanna, S., Brunskill, A., & Marquez, D. X. (2025). Systematic Review and Meta-Analysis of the Effects of Dance on Cognition and Depression in Healthy Older Adults. Medicine & Science in Sports & Exercise, 57(3), 490–500. 10.1249/MSS.0000000000003585

Jessen, F., Amariglio, R. E., Buckley, R. F., Van Der Flier, W. M., Han, Y., Molinuevo, J. L., Rabin, L., Rentz, D. M., Rodriguez-Gomez, O., Saykin, A. J., Sikkes, S. A. M., Smart, C. M., Wolfsgruber, S., & Wagner, M. (2020). The characterisation of subjective cognitive decline. The Lancet Neurology, 19(3), 271–278. 10.1016/S1474-4422(19)30368-0

Kempermann, G. (2019). Environmental enrichment, new neurons and the neurobiology of individuality. Nature Reviews Neuroscience, 20(4), 235–245. 10.1038/s41583-019-0120-x

Kempermann, G. (2022). Embodied Prevention. Frontiers in Psychology, 13, 841393. 10.3389/fpsyg.2022.841393

Kim, E. S., Tkatch, R., Martin, D., MacLeod, S., Sandy, L., & Yeh, C. (2021). Resilient aging: Psychological well-being and social well-being as targets for the promotion of healthy aging. Gerontology and Geriatric Medicine, 7. 10.1177/23337214211002951

Kivipelto, M., Mangialasche, F., & Ngandu, T. (2018). Lifestyle interventions to prevent cognitive impairment, dementia and Alzheimer disease. Nature Reviews Neurology, 14(11), 653–666. 10.1038/s41582-018-0070-3

Kivipelto, M., Mangialasche, F., Snyder, H. M., Allegri, R., Andrieu, S., Arai, H., Baker, L., Belleville, S., Brodaty, H., Brucki, S. M., Calandri, I., Caramelli, P., Chen, C., Chertkow, H., Chew, E., Choi, S. H., Chowdhary, N., Crivelli, L., Torre, R. D. L., … Carrillo, M. C. (2020). World-Wide FINGERS Network: A global approach to risk reduction and prevention of dementia. Alzheimer’s & Dementia, 16(7), 1078–1094. 10.1002/alz.12123

Klimecki, O., Marchant, N. L., Lutz, A., Poisnel, G., Chételat, G., & Collette, F. (2019). The impact of meditation on healthy ageing—The current state of knowledge and a roadmap to future directions. Current Opinion in Psychology, 28, 223–228. 10.1016/j.copsyc.2019.01.006

Koch, S. C., Riege, R. F. F., Tisborn, K., Biondo, J., Martin, L., & Beelmann, A. (2019). Effects of Dance Movement Therapy and Dance on Health-Related Psychological Outcomes. A Meta-Analysis Update. Frontiers in Psychology, 10, 1806. 10.3389/fpsyg.2019.01806

Kuznetsova, A., Brockhoff, P. B., & Christensen, R. H. B. (2017). **lmerTest** Package: Tests in Linear Mixed Effects Models. Journal of Statistical Software, 82(13). 10.18637/jss.v082.i13

Lenth, R. V., & Piaskowski, J. (2026). *emmeans: Estimated Marginal Means, aka Least-Squares Means* (Version 2.0.5) [Computer software]. https://rvlenth.github.io/emmeans/

Li, F., Harmer, P., Fitzgerald, K., & Winters-Stone, K. (2022). A cognitively enhanced online Tai Ji Quan training intervention for community-dwelling older adults with mild cognitive impairment: A feasibility trial. BMC Geriatrics, 22(1), 76. 10.1186/s12877-021-02747-0

Liu, Y., Hodges, S., Wu, J., Siegel, B., Velev, A., Yan, K., Ma, L., Vangel, M., Dickerson, B. C., Wong, B., & Kong, J. (2026). Telehealth-delivered multimodal mind–body intervention for mild cognitive impairment: A randomized feasibility trial toward scalable dementia prevention. Npj Dementia, 2(1), 39. 10.1038/s44400-026-00090-y

Livingston, G., Huntley, J., Liu, K. Y., Costafreda, S. G., Selbæk, G., Alladi, S., Ames, D., Banerjee, S., Burns, A., Brayne, C., Fox, N. C., Ferri, C. P., Gitlin, L. N., Howard, R., Kales, H. C., Kivimäki, M., Larson, E. B., Nakasujja, N., Rockwood, K., … Mukadam, N. (2024). Dementia prevention, intervention, and care: 2024 report of the Lancet standing Commission. The Lancet, 404(10452), 572–628. 10.1016/S0140-6736(24)01296-0

Lutz, A., Chételat, G., Collette, F., Klimecki, O. M., Marchant, N. L., & Gonneaud, J. (2021). The protective effect of mindfulness and compassion meditation practices on ageing: Hypotheses, models and experimental implementation. Ageing Research Reviews, 72, 101495. 10.1016/j.arr.2021.101495

Marchant, N. L., Barnhofer, T., Coueron, R., Wirth, M., Lutz, A., Arenaza-Urquijo, E. M., Collette, F., Poisnel, G., Demnitz-King, H., Schild, A.-K., Coll-Padros, N., Delphin-Combe, F., Whitfield, T., Schlosser, M., Gonneaud, J., Asselineau, J., Walker, Z., Krolak-Salmon, P., Molinuevo, J. L., … The Medit-Ageing Research Group. (2021). Effects of a Mindfulness-Based Intervention versus Health Self-Management on Subclinical Anxiety in Older Adults with Subjective Cognitive Decline: The SCD-Well Randomized Superiority Trial. Psychotherapy and Psychosomatics, 90(5), 341–350. 10.1159/000515669

Marchant, N. L., Bartres Faz, D., Stott, J., Terracciano, A., & Chételat, G. (2026). Psychological risk, protection and support in the context of dementia. Nature Mental Health. 10.1038/s44220-026-00748-9

Marseille, E., Kettner, H., Sgambati, T. J., Kahn, J. G., Bertozzi, S., Lucas, W., Carhart Harris, R., Keltner, D., & Raison, C. (2026). Well-being as a primary endpoint in clinical trials: A call for consensus. Npj Mental Health Research, 5(1), Article 39. 10.1038/s44184-026-00234-1

Mattle, M., Chocano-Bedoya, P. O., Fischbacher, M., Meyer, U., Abderhalden, L. A., Lang, W., Mansky, R., Kressig, R. W., Steurer, J., Orav, E. J., & Bischoff-Ferrari, H. A. (2020). Association of Dance-Based Mind-Motor Activities With Falls and Physical Function Among Healthy Older Adults: A Systematic Review and Meta-analysis. JAMA Network Open, 3(9), e2017688. 10.1001/jamanetworkopen.2020.17688

Mayring, P. (2022). Qualitative Inhaltsanalyse: Grundlagen und Techniken (13., überarbeitete Auflage). Beltz.

Morris, S. B. (2008). Estimating Effect Sizes From Pretest-Posttest-Control Group Designs. Organizational Research Methods, 11(2), 364–386. 10.1177/1094428106291059

Morris, S. B., & DeShon, R. P. (2002). Combining effect size estimates in meta-analysis with repeated measures and independent-groups designs. Psychological Methods, 7(1), 105–125. 10.1037/1082-989X.7.1.105

Nahum-Shani, I., Smith, S. N., Spring, B. J., Collins, L. M., Witkiewitz, K., Tewari, A., & Murphy, S. A. (2018). Just-in-Time Adaptive Interventions (JITAIs) in Mobile Health: Key Components and Design Principles for Ongoing Health Behavior Support. Annals of Behavioral Medicine, 52(6), 446–462. 10.1007/s12160-016-9830-8

Ngandu, T., Lehtisalo, J., Solomon, A., Levälahti, E., Ahtiluoto, S., Antikainen, R., Bäckman, L., Hänninen, T., Jula, A., Laatikainen, T., Lindström, J., Mangialasche, F., Paajanen, T., Pajala, S., Peltonen, M., Rauramaa, R., Stigsdotter-Neely, A., Strandberg, T., Tuomilehto, J., … Kivipelto, M. (2015). A 2 year multidomain intervention of diet, exercise, cognitive training, and vascular risk monitoring versus control to prevent cognitive decline in at-risk elderly people (FINGER): A randomised controlled trial. The Lancet, 385(9984), 2255–2263. 10.1016/S0140-6736(15)60461-5

Nicotra, A., Köbe, T., & Wirth, M. (2022). REMIND: Music – Movement – Mind: Ein Programm und Übungsmanual zur Gesundheitsförderung im Alter und Vorbeugung von Demenz. Logos Verlag Berlin. 10.30819/5504

Podolski, O. S., Whitfield, T., Schaaf, L., Cornaro, C., Köbe, T., Koch, S., & Wirth, M. (2023). The Impact of Dance Movement Interventions on Psychological Health in Older Adults without Dementia: A Systematic Review and Meta-Analysis. Brain Sciences, 13(7), 981. 10.3390/brainsci13070981

Posit team. (2025). RStudio: Integrated Development Environment for R [Computer software]. Posit Software, PBC.

Quinn, E. A., Millard, E., & Jones, J. M. (2025). Group arts interventions for depression and anxiety among older adults: A systematic review and meta-analysis. Nature Mental Health, 3(3), 374–386. 10.1038/s44220-024-00368-1

R Core Team. (2020). R: A Language and Environment for Statistical Computing. R Foundation for Statistical Computing. https://www.R-project.org/

Roach, J. C., Glusman, G., Rapozo, M. K., Merrill, D. A., Bramen, J., Hodes, J. F., Siddarth, P., Meysami, S., Elhelou, S. H. K., Glatt, R. M., Edens, L., Funk, C., Kelly, D., Shankle, W. R., Bredesen, D., Raji, C. A., & Hood, L. (2025). Multidomain therapy for Alzheimer’s disease: A scoping review of cognitive decline trials. Molecular Neurodegeneration, 20(1), 125. 10.1186/s13024-025-00912-2

Rodriguez, F. S., Hofbauer, L. M., Reppermund, S., Samtani, S., & Röhr, S. (2025). Updating risk and protective factors for dementia in older adults. Nature Reviews Psychology, 4(5), 322–335. 10.1038/s44159-025-00438-w

Rosado, H., Motta, P., Cruz-Ferreira, A., & Pereira, C. (2026). Promoting Well-Being in Community-Dwelling Older Adults: Effects of a Creative-Dance-Mediated Psychomotor Intervention on Life Satisfaction and Affect. Nursing Reports, 16(5), 174. 10.3390/nursrep16050174

Rosenberg, A., Mangialasche, F., Ngandu, T., Solomon, A., & Kivipelto, M. (2020). Multidomain Interventions to Prevent Cognitive Impairment, Alzheimer’s Disease, and Dementia: From FINGER to World-Wide FINGERS. The Journal of Prevention of Alzheimer’s Disease, 7(1), 29–36. 10.14283/jpad.2019.41

Sajnani, N., Ibanez, A., Sonke, J. K., Vessel, E., Sacco, P. L., Lawlor, B., Orkibi, H., Shaheed, A., Brinza, T., Bahr, E., Ho, R. T. H., Sheshadri, S., Cotterell, D., Adewale, K., Giurca, B. C., Fietje, N., & Fancourt, D. (2026). The arts as a global health resource: Key priorities for future research. The Lancet, 408(10563), 1518–1524. 10.1016/S0140-6736(26)00610-0

Schlosser, M., Demnitz-King, H., Barnhofer, T., Collette, F., Gonneaud, J., Chételat, G., Jessen, F., Kliegel, M., Klimecki, O. M., Lutz, A., Marchant, N. L., & Medit-Ageing Research Group. (2023). Effects of a mindfulness-based intervention and a health self-management programme on psychological well-being in older adults with subjective cognitive decline: Secondary analyses from the SCD-Well randomised clinical trial. PLOS ONE, 18(12), e0295175. 10.1371/journal.pone.0295175

Schlosser, M., Klimecki, O. M., Collette, F., Gonneaud, J., Kliegel, M., Marchant, N. L., Chételat, G., Lutz, A., & for the Medit-Ageing Research Group. (2023). An 18-month meditation training selectively improves psychological well-being in older adults: A secondary analysis of a randomised controlled trial. PLOS ONE, 18(12), e0294753. 10.1371/journal.pone.0294753

Seidler, K. J., Duncan, R. P., McNeely, M. E., Hackney, M. E., & Earhart, G. M. (2017). Feasibility and preliminary efficacy of a telerehabilitation approach to group adapted tango instruction for people with Parkinson disease. Journal of Telemedicine and Telecare, 23(8), 740–746. 10.1177/1357633X16668092

Seifert, A., Cotten, S. R., & Xie, B. (2021). A Double Burden of Exclusion? Digital and Social Exclusion of Older Adults in Times of COVID-19. The Journals of Gerontology: Series B, 76(3), e99–e103. 10.1093/geronb/gbaa098

Shim, M., Kavanaugh, M., Lacson, C., Goldstein-Levitas, N., Chang, H., Zhang, F., Palekar, N., Gonzalez, A., & Fisher, K. (2024). Connected through movement: A feasibility study of online mindfulness-based dance/movement therapy for older adults with age-related cognitive decline during COVID-19. Aging & Mental Health, 28(12), 1676–1685. 10.1080/13607863.2024.2364754

Stahl, B., Becker, K., Kocyigit, K., Denzler, P., & Röder, P. (2024). Link between post-stroke psychopathology and scope-of-action awareness. Therapeutic Advances in Neurological Disorders, 17, 17562864241282633. 10.1177/17562864241282633

Stamer, S., Lipska-Dieck, A., Luft, M., Reif, K. P., Koch, S. C., Mauer, R., Klimecki, O., & Wirth, M. (2026). Feasibility and effects of an online multimodal mind-body intervention on mental and physical well-being in older adults: The REMINDer randomized controlled study. Alzheimer’s & Dementia: Behavior & Socioeconomics of Aging, 2(1), e70071. 10.1002/bsa3.70071

Tang, Y.-Y., Hölzel, B. K., & Posner, M. I. (2015). The neuroscience of mindfulness meditation. Nature Reviews Neuroscience, 16(4), 213–225. 10.1038/nrn3916

Topp, C. W., Østergaard, S. D., Søndergaard, S., & Bech, P. (2015). The WHO-5 Well-Being Index: A Systematic Review of the Literature. Psychotherapy and Psychosomatics, 84(3), 167–176. 10.1159/000376585

UNESCO Institute for Statistics. (2025). ISCED Mappings and Diagrams: Germany. UNESCO Institute for Statistics. https://www.uis.unesco.org/en/methods-and-tools/isced/mapping-and-diagrams?hub=12

Wirth, M., Stamer, S., Podolski, O., Maßalsky, A., Koch, S. C., & Klimecki, O. (2025). REMINDer randomized controlled study: Feasibility and impact of an online multimodal mind-body intervention in older adults. Alzheimer’s & Dementia: Behavior & Socioeconomics of Aging, 1(3), e70032. 10.1002/bsa3.70032

World Health Organization (Ed.). (2005). Promoting mental health: Concepts, emerging evidence, practice. World Health Organization.

World Health Organization. (2026). Risk reduction of cognitive decline and dementia: WHO guidelines, second edition. https://www.who.int/publications/i/item/9789240123557

Yesavage, J. A., Brink, T. L., Rose, T. L., Lum, O., Huang, V., Adey, M., & Leirer, V. O. (1982). Development and validation of a geriatric depression screening scale: A preliminary report. Journal of Psychiatric Research, 17(1), 37–49. 10.1016/0022-3956(82)90033-4

Zhang, H., Gao, Y., Zhang, Y., & Ma, H. (2025). Effects of dance interventions on cognitive function, balance, mobility, and life quality in older adults: A systematic review and Bayesian network meta-analysis. Archives of Gerontology and Geriatrics, 131, 105775. 10.1016/j.archger.2025.105775

Zülke, A. E., Pabst, A., Luppa, M., Oey, A., Weise, S., Fankhänel, T., Kosilek, R. P., Schillok, H., Brettschneider, C., Czock, D., Wiese, B., Thyrian, J. R., Hoffmann, W., Frese, T., Gensichen, J., König, H., Kaduszkiewicz, H., & Riedel-Heller, S. G. (2024). Effects of a multidomain intervention against cognitive decline on dementia risk profiles—Results from the AgeWell.de trial. Alzheimer’s & Dementia, 20(8), 5684–5694. 10.1002/alz.14097

