## Supplement for "Advancing Scalable Dementia Prevention: Psychological Well-Being and Multidimensional Secondary Outcomes of the Online Arts- and Mindfulness-Based *REMIND*er Randomized Controlled Study"

### Table S1. CONSORT 2025 Checklist of Information to Include When Reporting Randomized Trials.

| Section/topic | No | CONSORT 2025 checklist item description | Extension for Pilot Trials | Reported on page no. |
| --- | --- | --- | --- | --- |
| **Title and abstract** | | | | |
| Title and structured abstract | 1a | Identification as a randomized trial | Identification as a pilot or feasibility randomized trial in the title | 1 |
| | 1b | Structured summary of the trial design, methods, results, and conclusions | Structured summary of pilot trial design, methods, results, and conclusions | 3 |
| **Open science** | | | | |
| Trial registration | 2 | Name of trial registry, identifying number (with URL) and date of registration | Registration number for pilot trial and name of trial registry | 3 |
| Protocol and statistical analysis plan | 3 | Where the trial protocol and statistical analysis plan can be accessed | Where the pilot trial protocol can be accessed, if available | 7 |
| Data sharing | 4 | Where and how the individual de-identified participant data (including data dictionary), statistical code and any other materials can be accessed | | 40 |
| Funding and conflicts of interests | 5a | Sources of funding and other support (e.g., supply of drugs), and role of funders in the design, conduct, analysis and reporting of the trial | Sources of funding and other support (such as supply of drugs), role of funders | 40 |

| | | | | |
|---|---|---|---|---|
| | 5b | Financial and other conflicts of interest of the manuscript authors | | 41 |
| **Introduction** | | | | |
| Background and rationale | 6 | Scientific background and rationale | Scientific background and explanation of rationale for future definitive trial, and reasons for randomized pilot trial | 4-6 |
| Objectives | 7 | Specific objectives related to benefits and harms | Specific objectives or research questions for pilot trial | 6 |
| **Methods** | | | | |
| Patient and public involvement | 8 | Details of patient or public involvement in the design, conduct and reporting of the trial | | 9-10 |
| Trial design | 9 | Description of trial design including type of trial (e.g., parallel group, crossover), allocation ratio, and framework (e.g., superiority, equivalence, non-inferiority, exploratory) | Description of pilot trial design (such as parallel, factorial) including allocation ratio | 7-10 |
| Changes to trial protocol | 10 | Important changes to the trial after it commenced including any outcomes or analyses that were not prespecified, with reason | Important changes to methods after pilot trial commencement (such as eligibility criteria), with reasons | - |
| Trial setting | 11 | Settings (e.g., community, hospital) and locations (e.g., countries, sites) where the trial was conducted | Settings and locations where the data were collected | 7 |
| Eligibility criteria | 12a | Eligibility criteria for participants | Eligibility criteria for participants | 9-10 |
| | 12b | If applicable, eligibility criteria for sites and for individuals delivering the interventions (e.g., surgeons, physiotherapists) | | - |
| Intervention and comparator | 13 | Intervention and comparator with sufficient details to allow replication. If relevant, where additional materials describing the intervention and comparator (e.g., intervention manual) can be accessed | The interventions for each group with sufficient details to allow replication, including how and when they were actually administered | 8-9 |
| Outcomes | 14 | Prespecified primary and secondary outcomes, including the specific measurement variable (e.g., systolic blood pressure), analysis metric (e.g., change from baseline, final value, time to event), method | Completely defined prespecified assessments or measurements to address each pilot trial objective specified in 2b, including how and when they were assessed | 11-15 |

| | | | | |
|---|---|---|---|---|
| | | of aggregation (e.g., median, proportion), and time point for each outcome | | |
| Harms | 15 | How harms were defined and assessed (eg, systematically, non-systematically) | All important harms or unintended effects in each group | |
| Sample size | 16a | How sample size was determined, including all assumptions supporting the sample size calculation | Rationale for numbers in the pilot trial | 15 |
| | 16b | Explanation of any interim analyses and stopping guidelines | When applicable, explanation of any interim analyses and stopping guidelines | - |
| Randomization: | | | | |
| Sequence generation | 17a | Who generated the random allocation sequence and the method used | Method used to generate the random allocation sequence | 10 |
| | 17b | Type of randomization and details of any restriction (e.g., stratification, blocking and block size) | Type of randomization(s); details of any restriction (such as blocking and block size) | 10 |
| Allocation concealment mechanism | 18 | Mechanism used to implement the random allocation sequence (e.g., central computer/telephone; sequentially numbered, opaque, sealed containers), describing any steps to conceal the sequence until interventions were assigned | Mechanism used to implement random allocation sequence (e.g., sealed envelopes, central randomization), describing steps to conceal allocation | 10 |
| Implementation | 19 | Whether the personnel who enrolled and those who assigned participants to the interventions had access to the random allocation sequence | Who generated the random allocation sequence, who enrolled participants, and who assigned participants to interventions | 7, 10 |
| Blinding | 20a | Who was blinded after assignment to interventions (e.g., participants, care providers, outcome assessors, data analysts) | If done, who was blinded after assignment to interventions and how | 15 |
| | 20b | If blinded, how blinding was achieved and description of the similarity of interventions | If relevant, description of the similarity of interventions | - |
| Statistical methods | 21a | Statistical methods used to compare groups for primary and secondary outcomes, including harms | Methods used to address each pilot trial objective whether qualitative or quantitative | 15-18 |
| | 21b | Definition of who is included in each analysis (e.g., all randomized participants), and in which group | | 15 |

| | | | | |
|---|---|---|---|---|
| | 21c | How missing data were handled in the analysis | | 17 |
| | 21d | Methods for any additional analyses (e.g., subgroup and sensitivity analyses), distinguishing prespecified from post hoc | | - |
| **Results** | | | | |
| Participant flow, including flow diagram | 22a | For each group, the numbers of participants who were randomly assigned, received intended intervention, and were analyzed for the primary outcome | For each group, the numbers of participants who were approached and/or assessed for eligibility, randomly assigned, received intended treatment, and were assessed for each objective | 19-21<br>Figure 1 |
| | 22b | For each group, losses and exclusions after randomization, together with reasons | For each group, losses and exclusions after randomization, together with reasons | 19-21<br>Figure 1 |
| Recruitment | 23a | Dates defining the periods of recruitment and follow-up for outcomes of benefits and harms | Dates defining the periods of recruitment and follow-up | 19 |
| | 23b | If relevant, why the trial ended or was stopped | Why the pilot trial ended or was stopped | - |
| Intervention and comparator delivery | 24a | Intervention and comparator as they were actually administered (e.g., where appropriate, who delivered the intervention/comparator, how participants adhered, whether they were delivered as intended (fidelity)) | | 8-9 |
| | 24b | Concomitant care received during the trial for each group | | |
| Baseline data | 25 | A table showing baseline demographic and clinical characteristics for each group | A table showing baseline demographic and clinical characteristics for each group | 21-23<br>Table 1 |
| Number analyzed, outcomes and estimation | 26 | For each primary and secondary outcome, by group:<br>● the number of participants included in the analysis<br>● the number of participants with available data at the outcome time point | For each objective, number of participants (denominator) included in each analysis | 23-29 |

| | | | | |
|---|---|---|---|---|
| | | ● result for each group, and the estimated effect size and its precision (such as 95% confidence interval)<br>● for binary outcomes, presentation of both absolute and relative effect size | | |
| Harms | 27 | All harms or unintended events in each group | All important harms or unintended effects in each group | - |
| Ancillary analyses | 28 | Any other analyses performed, including subgroup and sensitivity analyses, distinguishing pre-specified from post hoc | Results of any other analyses performed that could be used to inform the future definitive trial | 29-32<br>Supplementary Tables S3, Tables S4, S5, S6 |
| **Discussion** | | | | |
| Interpretation | 29 | Interpretation consistent with results, balancing benefits and harms, and considering other relevant evidence | Interpretation consistent with pilot trial objectives and findings, balancing potential benefits and harms, and considering other relevant evidence | 32-37 |
| Limitations | 30 | Trial limitations, addressing sources of potential bias, imprecision, generalizability, and, if relevant, multiplicity of analyses | Pilot trial limitations, addressing sources of potential bias and remaining uncertainty about feasibility | 37 |
