## Supplement for "Advancing Scalable Dementia Prevention: Psychological Well-Being and Multidimensional Secondary Outcomes of the Online Arts- and Mindfulness-Based *REMIND*er Randomized Controlled Study"

### 1.1 Supplementary Methods

**Table S2. List of Secondary Outcome Measures.**

| Outcome measures | Measure description | Potential score range |
| --- | --- | --- |
| **Cognitive outcomes** | | |
| **ECog-12, total** | Subjective (perceived) cognitive function is assessed by the Everyday Cognition Scales (ECog-12), short form. Instruction adapted, total score is a mean, higher scores indicate higher subjective cognitive decline (Tomaszewski Farias et al., 2008, 2011). | 1 – 4 |
| **WLMT, immediate recall** | Immediate recall is assessed by the Word List Memory Test (WLMT) from the Consortium to Establish a Registry for Alzheimer's Disease (CERAD). Instruction adapted, total score is a sum of correctly recalled words, higher scores indicate better episodic memory function (J. C. Morris et al., 1989). | 0 – 10 |
| **WLMT, delayed recall** | Delayed recall is assessed by the Word List Memory Test (WLMT) from the Consortium to Establish a Registry for Alzheimer's Disease (CERAD). Instruction adapted, total score is a sum of correctly recalled words, higher scores indicate better episodic memory function (J. C. Morris et al., 1989). | 0 – 10 |
| **WLMT, recognition** | Recognition is assessed by the Word List Memory Test (WLMT) from the Consortium to Establish a Registry for Alzheimer's Disease (CERAD). Instruction adapted, total score is a percentage of correctly recognized words, higher scores indicate better episodic memory function (J. C. Morris et al., 1989). | 0 – 100 |
| **Physical and sensory outcomes** | | |
| **TFI** | Multidimensional frailty is assessed by the Tilburg frailty indicator (TFI), total score is a sum, higher scores indicate higher frailty (Freitag et al., 2016). | 0 – 15 |

| | | |
|---|---|---|
| **MAIA-2** | Interoceptive awareness is assessed by the Multidimensional Assessment of Interoceptive Awareness, Version 2 (MAIA-2), 4-item subscale: noticing, total score is a sum, higher scores indicate greater bodily awareness (Eggart et al., 2021; Mehling et al., 2018). | 0 – 5 |
| **BSE** | Body self-efficacy is assessed by the Body Self-Efficacy Scale (BSE), total score is a mean, higher scores indicate greater self-perception of bodily abilities (Fuchs & Koch, 2014). | 0 – 5 |
| **Psychological and emotional outcomes** | | |
| **PWB** | Psychological well-being is assessed by Psychological Well-Being Scales (PWB), 18-items short form, total score is a sum of item scores across six dimensions of psychological well-being, higher scores indicate greater psychological well-being (Ryff, 2014; Ryff & Keyes, 1995). For the purpose of this study, the German translation pf the PWB was provided by the SCD-Well trial research team (Marchant et al., 2021). | 18 – 126 |
| **HSI-24, positive emotion** | A positive emotional state is assessed by the Heidelberg State Inventory (HSI-24), total score is a sum, with higher scores indicating higher emotional well-being (Koch et al., 2007). | 1 – 5 |
| **HSI-24, negative emotion** | A negative emotional state is assessed by the Heidelberg State Inventory (HSI-24), total score is a sum, with higher scores indicating higher levels of negative affect (and thus lower emotional well-being) (Koch et al., 2007). | 1 – 5 |
| **L1** | Life satisfaction is assessed by the General Life Satisfaction Short Scale (German: Kurzskala zur Erfassung der Allgemeinen Lebenszufriedenheit, L1), total score is a single-item, higher scores indicate greater satisfaction with life (Beierlein et al., 2015). | 1 – 10 |
| **FFA** | Mindfulness is assessed by the Freiburg Mindfulness Inventory (German: Freiburger Fragebogen zur Achtsamkeit, FFA), total score is a sum, higher scores indicate more mindfulness (Buchheld, 2000; Walach et al., 2006). | 14 – 56 |
| **PSS** | Perceived stress is assessed by the Perceived Stress Scale (PSS), total score is a sum, higher scores indicate greater levels of perceived stress (Schneider et al., 2020). | 10 – 50 |
| **STAI** | Anxiety symptoms are assessed by the State-Trait Anxiety Inventory, short form, total score is a sum, higher scores indicate higher anxiety (Spielberger et al., 1983; Zsido et al., 2020). Note that instructions were adapted. | 5 – 20 |
| **Social outcomes** | | |

| | | |
|---|---|---|
| **LS-S** | Perceived loneliness is assessed by the Loneliness Scale-SOEP (LS-S), Version of the German Socio-Economic Panel Study (SOEP), short form, total score is a sum, with higher scores indicating greater perceived loneliness / lower perceived social integration (Hughes et al., 2004; Richter & Weinhardt, 2013). | 3 – 15 |
| **IOS,<br>family and friends** | Perceived social closeness to family and friends is assessed by the Inclusion of Other in the Self (IOS), total score is a single-item, higher scores indicate more overlap indicating higher social connectedness (Aron et al., 1992). | 1 – 7 |
| **IOS,<br>far** | Perceived social closeness to the broader community is assessed by the Inclusion of Other in the Self (IOS), total score is a single-item, higher scores indicate more overlap indicating higher social connectedness (Aron et al., 1992). | 1 – 7 |
| **Lifestyle outcomes** | | |
| **PASE** | Physical activity is assessed by the Physical Activity Scale for the Elderly (PASE), total score is a weighted sum of activity-specific scores, higher scores indicate greater physical activity (Märki, 2004; Washburn et al., 1993). | 0 – no predefined upper limit |
| **LSNS-6** | Social activity is assessed by the 6-item Lubben Social Network Scale (LSNS-6), total score is a sum, higher scores indicate larger and more supportive social networks of family and friends (Lubben, 1988; Lubben et al., 2006). | 0 – 30 |
| **JSS** | Sleep quality is assessed by the Jenkins 4-item Sleep Scale (JSS-4), total score is the sum of item scores assessing frequency of sleep problems over the past month. Higher scores indicate more sleep problems (Tibubos et al., 2020). | 0 – 20 |
| **Exploratory and observational outcomes** | | |
| **SWE** | General self-efficacy is assessed by the General Self-Efficacy Scale (German: Skala zur Allgemeinen Selbstwirksamkeit, SWE), total score is a sum, higher scores indicate greater perceived self-efficacy (Jerusalem & Schwarzer, 2003). | 10 – 40 |
| **DOF-BREVE-SR,<br>total** | Multidimensional functioning related to dance/movement therapy is assessed using the 18-item self-report short version of the Dunphy Outcomes Framework (DOF-BREVE-SR), total score is a mean, with higher scores indicating more positive outcomes across six domains (Dunphy et al., 2023). For the purpose of this study, the DOF-BREVE-SR was translated from English into German by the research team. | 1 – 10 |

***Note:*** *Measures were assessed from pre-intervention (t1; week 0) to post-intervention (t2; week 6) to post-delayed-intervention/follow-up (t3; week 12). Where available, short forms were used to reduce assessment burden, and the instructions for the outcome assessment instruments were systematically adapted to ensure suitability for online administration (Wirth et al., 2025).*

***Key:*** *BSE, Body Self-Efficacy Scale; DOF-BREVE-SR, Dunphy Outcomes Framework, self-report short version; ECog-12, 12-item Everyday Cognition Scale; FFA, Freiburg Mindfulness Inventory (German: Freiburger Fragebogen zur Achtsamkeit); HSI, Heidelberg State Inventory; IOS, Inclusion of Other in the Self Scale; JSS-4, 4-item Jenkins Sleep Scale; L1, General Life Satisfaction Short Scale (German: Kurzskala zur Erfassung der Allgemeinen Lebenszufriedenheit); LSNS-*

*6, 6-item Lubben Social Network Scale; LS-S, Loneliness Scale-SOEP, Version of the German Socio-Economic Panel Study (SOEP); MAIA-2, Multidimensional Assessment of Interoceptive Awareness, Version 2; PASE, Physical Activity Scale for the Elderly; PSS, Perceived Stress Scale; PWB, Psychological Well-Being Scale; STAI, State-Trait Anxiety Inventory; SWE, General Self-Efficacy Scale (German: Skala zur Allgemeinen Selbstwirksamkeit); TFI, Tilburg Frailty Indicator; WLMT, Word List Memory Test adapted from the Consortium to Establish a Registry for Alzheimer's Disease (CERAD); t1, baseline/pre-intervention assessment; t2, post-intervention assessment; t3, follow-up assessment.*

### 1.2 Statistical Analysis: Model Specifications and Formulas

Degrees of freedom & Hedges’ bias-correction factor:

$$m = n_T + n_C - 2$$

$$c_p = \frac{\Gamma!\left(\frac{m}{2}\right)}{\sqrt{\frac{m}{2}}\ \Gamma!\left(\frac{m-1}{2}\right)}$$

Pooled pre-test standard deviation (SD):

$$SD_{pre} = \sqrt{\frac{(n_T - 1)\, s_{pre,T}^2 + (n_C - 1)\, s_{pre,C}^2}{m}}$$

Point estimate: d_ppc2 (S. B. Morris, 2008):

$$d_{ppc2} = c_p \cdot \frac{\left(\bar{x}_{post,T} - \bar{x}_{pre,T}\right) - \left(\bar{x}_{post,C} - \bar{x}_{pre,C}\right)}{SD_{pre}}$$

Pooled pre/post correlation (*r*):

$$r_{pooled} = \frac{(n_T - 1)\, r_T + (n_C - 1)\, r_C}{m}$$

Exact sampling variance (S. B. Morris & DeShon, 2002):

$$\widehat{\mathrm{Var}}\left(d_{ppc2}\right) = c_p^2\ 2\left(1 - r_{pooled}\right)\left(\frac{1}{n_T} + \frac{1}{n_C}\right)\frac{m}{m-2}\left[1 + \frac{\delta^2}{2\left(1 - r_{pooled}\right)\left(\frac{1}{n_T} + \frac{1}{n_C}\right)}\right] - \delta^2$$

$$\delta = \frac{d_{ppc2}}{c_p}$$

$$SE\left(d_{ppc2}\right) = \sqrt{\widehat{\mathrm{Var}}\left(d_{ppc2}\right)}$$

Wald (normal-approximation) 95% confidence interval:

$$\mathrm{CI}_{95\%} = \left[\, d_{ppc2} - z_{1-\alpha/2} \cdot SE\left(d_{ppc2}\right),\ d_{ppc2} + z_{1-\alpha/2} \cdot SE\left(d_{ppc2}\right)\right]$$

$$\alpha = 0.05$$

### 1.3 Supplementary Results

#### Table S3. Descriptive Statistics for Between-Group Effect Size Calculations and Future Meta-Analyses.

| Outcome | Time Interval | Group | n | Mean (pre) | SD (pre) | Mean (post) | SD (post) | r (pre–post) |
|---|---|---|---|---|---|---|---|---|
| ECog-12 | t1 to t2 | Early Intervention | 27 | 1.61 | 0.59 | 1.56 | 0.53 | 0.80 |
| ECog-12 | t1 to t2 | Delayed Intervention | 29 | 1.45 | 0.41 | 1.41 | 0.35 | 0.76 |
| ECog-12 | t2 to t3 | Early Intervention | 27 | 1.56 | 0.53 | 1.56 | 0.51 | 0.90 |
| ECog-12 | t2 to t3 | Delayed Intervention | 25 | 1.39 | 0.34 | 1.34 | 0.28 | 0.77 |
| WLMT, immediate recall | t1 to t2 | Early Intervention | 27 | 6.00 | 2.92 | 6.70 | 3.27 | 0.56 |
| WLMT. immediate recall | t1 to t2 | Delayed Intervention | 29 | 6.83 | 3.31 | 7.35 | 3.34 | 0.68 |
| WLMT. immediate recall | t2 to t3 | Early Intervention | 27 | 6.70 | 3.27 | 7.37 | 3.25 | 0.73 |
| WLMT. immediate recall | t2 to t3 | Delayed Intervention | 25 | 7.16 | 3.51 | 8.20 | 2.72 | 0.52 |
| WLMT. delayed recall | t1 to t2 | Early Intervention | 27 | 4.26 | 3.48 | 5.52 | 3.98 | 0.58 |
| WLMT. delayed recall | t1 to t2 | Delayed Intervention | 29 | 6.21 | 3.40 | 6.28 | 3.60 | 0.61 |
| WLMT, delayed recall | t2 to t3 | Early Intervention | 27 | 5.52 | 3.98 | 6.19 | 3.60 | 0.77 |
| WLMT, delayed recall | t2 to t3 | Delayed Intervention | 25 | 6.04 | 3.71 | 7.12 | 3.48 | 0.70 |
| WLMT, recognition | t1 to t2 | Early Intervention | 27 | 93.33 | 8.20 | 96.67 | 6.79 | 0.85 |
| WLMT, recognition | t1 to t2 | Delayed Intervention | 29 | 96.21 | 5.45 | 97.59 | 3.92 | 0.52 |
| WLMT, recognition | t2 to t3 | Early Intervention | 27 | 96.67 | 6.79 | 97.41 | 4.68 | 0.75 |
| WLMT, recognition | t2 to t3 | Delayed Intervention | 25 | 97.40 | 4.11 | 98.40 | 4.26 | 0.64 |
| TFI | t1 to t2 | Early Intervention | 27 | 5.00 | 3.08 | 4.85 | 3.11 | 0.76 |
| TFI | t1 to t2 | Delayed Intervention | 29 | 4.21 | 2.82 | 4.69 | 3.16 | 0.87 |
| TFI | t2 to t3 | Early Intervention | 27 | 4.85 | 3.11 | 4.85 | 3.30 | 0.90 |
| TFI | t2 to t3 | Delayed Intervention | 25 | 4.76 | 3.36 | 4.52 | 3.03 | 0.85 |
| MAIA-2, noticing | t1 to t2 | Early Intervention | 27 | 3.33 | 1.02 | 3.62 | 0.95 | 0.83 |

| | | | | | | | | |
|---|---|---|---|---|---|---|---|---|
| MAIA-2, noticing | t1 to t2 | Delayed Intervention | 29 | 3.54 | 0.79 | 3.57 | 0.90 | 0.52 |
| MAIA-2, noticing | t2 to t3 | Early Intervention | 27 | 3.62 | 0.95 | 3.65 | 1.00 | 0.87 |
| MAIA-2, noticing | t2 to t3 | Delayed Intervention | 25 | 3.53 | 0.87 | 3.69 | 0.70 | 0.75 |
| BSE | t1 to t2 | Early Intervention | 27 | 3.57 | 0.84 | 3.57 | 0.82 | 0.91 |
| BSE | t1 to t2 | Delayed Intervention | 29 | 3.61 | 0.70 | 3.56 | 0.84 | 0.89 |
| BSE | t2 to t3 | Early Intervention | 27 | 3.57 | 0.82 | 3.53 | 0.79 | 0.78 |
| BSE | t2 to t3 | Delayed Intervention | 25 | 3.46 | 0.82 | 3.63 | 0.79 | 0.77 |
| PWB | t1 to t2 | Early Intervention | 27 | 99.15 | 10.33 | 101.67 | 10.60 | 0.75 |
| PWB | t1 to t2 | Delayed Intervention | 29 | 98.79 | 10.01 | 96.17 | 14.40 | 0.74 |
| PWB | t2 to t3 | Early Intervention | 27 | 101.67 | 10.60 | 99.52 | 11.00 | 0.90 |
| PWB | t2 to t3 | Delayed Intervention | 25 | 95.00 | 14.43 | 98.64 | 10.59 | 0.70 |
| HSI, positive | t1 to t2 | Early Intervention | 27 | 3.90 | 0.90 | 3.88 | 0.95 | 0.66 |
| HSI, positive | t1 to t2 | Delayed Intervention | 29 | 4.01 | 0.75 | 3.92 | 0.84 | 0.53 |
| HSI, positive | t2 to t3 | Early Intervention | 27 | 3.88 | 0.95 | 4.07 | 0.82 | 0.82 |
| HSI, positive | t2 to t3 | Delayed Intervention | 25 | 3.91 | 0.83 | 4.05 | 0.72 | 0.59 |
| HSI, negative | t1 to t2 | Early Intervention | 27 | 2.20 | 0.81 | 2.23 | 0.78 | 0.67 |
| HSI, negative | t1 to t2 | Delayed Intervention | 29 | 1.97 | 0.65 | 2.06 | 0.80 | 0.52 |
| HSI, negative | t2 to t3 | Early Intervention | 27 | 2.23 | 0.78 | 2.16 | 0.78 | 0.79 |
| HSI, negative | t2 to t3 | Delayed Intervention | 25 | 2.15 | 0.81 | 1.92 | 0.71 | 0.65 |
| L1 | t1 to t2 | Early Intervention | 27 | 7.52 | 1.91 | 7.89 | 1.76 | 0.74 |
| L1 | t1 to t2 | Delayed Intervention | 29 | 7.83 | 1.42 | 7.86 | 1.38 | 0.68 |
| L1 | t2 to t3 | Early Intervention | 27 | 7.89 | 1.76 | 7.33 | 2.37 | 0.76 |
| L1 | t2 to t3 | Delayed Intervention | 25 | 7.72 | 1.40 | 8.04 | 1.49 | 0.55 |
| FFA | t1 to t2 | Early Intervention | 27 | 37.93 | 8.43 | 40.59 | 7.63 | 0.89 |
| FFA | t1 to t2 | Delayed Intervention | 29 | 39.52 | 6.27 | 39.62 | 6.63 | 0.88 |
| FFA | t2 to t3 | Early Intervention | 27 | 40.59 | 7.63 | 40.56 | 6.78 | 0.91 |
| FFA | t2 to t3 | Delayed Intervention | 25 | 39.52 | 6.95 | 39.08 | 5.97 | 0.89 |
| PSS | t1 to t2 | Early Intervention | 27 | 23.85 | 8.17 | 23.48 | 7.00 | 0.82 |
| PSS | t1 to t2 | Delayed Intervention | 29 | 24.10 | 5.05 | 24.28 | 6.28 | 0.79 |
| PSS | t2 to t3 | Early Intervention | 27 | 23.48 | 7.00 | 24.74 | 6.90 | 0.87 |

| | | | | | | | | |
|---|---|---|---|---|---|---|---|---|
| PSS | t2 to t3 | Delayed Intervention | 25 | 24.84 | 5.96 | 24.32 | 5.75 | 0.75 |
| STAI | t1 to t2 | Early Intervention | 27 | 8.52 | 2.75 | 8.82 | 3.31 | 0.64 |
| STAI | t1 to t2 | Delayed Intervention | 29 | 8.17 | 2.62 | 9.03 | 2.84 | 0.81 |
| STAI | t2 to t3 | Early Intervention | 27 | 8.82 | 3.31 | 8.30 | 3.15 | 0.87 |
| STAI | t2 to t3 | Delayed Intervention | 25 | 9.28 | 2.92 | 8.72 | 2.85 | 0.78 |
| LS-S | t1 to t2 | Early Intervention | 27 | 7.04 | 2.61 | 6.48 | 2.49 | 0.85 |
| LS-S | t1 to t2 | Delayed Intervention | 29 | 6.97 | 2.41 | 7.10 | 2.21 | 0.85 |
| LS-S | t2 to t3 | Early Intervention | 27 | 6.48 | 2.49 | 6.63 | 2.92 | 0.92 |
| LS-S | t2 to t3 | Delayed Intervention | 25 | 7.08 | 2.16 | 6.68 | 2.02 | 0.80 |
| IOS, near | t1 to t2 | Early Intervention | 27 | 4.37 | 1.57 | 4.41 | 1.47 | 0.90 |
| IOS, near | t1 to t2 | Delayed Intervention | 29 | 4.48 | 1.30 | 4.28 | 1.19 | 0.63 |
| IOS, near | t2 to t3 | Early Intervention | 27 | 4.41 | 1.47 | 4.37 | 1.62 | 0.84 |
| IOS, near | t2 to t3 | Delayed Intervention | 25 | 4.20 | 1.16 | 4.44 | 1.36 | 0.79 |
| IOS, far | t1 to t2 | Early Intervention | 27 | 4.22 | 1.37 | 4.15 | 1.46 | 0.62 |
| IOS, far | t1 to t2 | Delayed Intervention | 29 | 4.48 | 1.21 | 4.31 | 1.49 | 0.68 |
| IOS, far | t2 to t3 | Early Intervention | 27 | 4.15 | 1.46 | 4.19 | 1.30 | 0.75 |
| IOS, far | t2 to t3 | Delayed Intervention | 25 | 4.28 | 1.49 | 4.36 | 1.60 | 0.60 |
| PASE | t1 to t2 | Early Intervention | 27 | 125.09 | 48.52 | 133.89 | 78.10 | 0.70 |
| PASE | t1 to t2 | Delayed Intervention | 29 | 148.77 | 75.12 | 146.44 | 87.15 | 0.76 |
| PASE | t2 to t3 | Early Intervention | 27 | 133.89 | 78.10 | 127.79 | 74.67 | 0.76 |
| PASE | t2 to t3 | Delayed Intervention | 25 | 148.45 | 89.27 | 159.45 | 88.36 | 0.88 |
| LSNS-6 | t1 to t2 | Early Intervention | 27 | 16.48 | 5.88 | 16.96 | 6.07 | 0.76 |
| LSNS-6 | t1 to t2 | Delayed Intervention | 29 | 16.93 | 4.79 | 16.24 | 5.08 | 0.81 |
| LSNS-6 | t2 to t3 | Early Intervention | 27 | 16.96 | 6.07 | 16.78 | 6.07 | 0.90 |
| LSNS-6 | t2 to t3 | Delayed Intervention | 25 | 15.64 | 5.13 | 16.64 | 4.47 | 0.83 |
| JSS-4 | t1 to t2 | Early Intervention | 27 | 9.19 | 4.79 | 8.33 | 5.19 | 0.76 |
| JSS-4 | t1 to t2 | Delayed Intervention | 29 | 8.10 | 5.65 | 8.45 | 6.09 | 0.84 |
| JSS-4 | t2 to t3 | Early Intervention | 27 | 8.33 | 5.19 | 8.67 | 6.10 | 0.79 |
| JSS-4 | t2 to t3 | Delayed Intervention | 25 | 8.12 | 5.77 | 6.60 | 4.42 | 0.65 |
| SWE | t1 to t2 | Early Intervention | 27 | 29.78 | 4.41 | 30.37 | 4.80 | 0.83 |

| | | | | | | | | |
|---|---|---|---|---|---|---|---|---|
| SWE | t1 to t2 | Delayed Intervention | 29 | 29.86 | 4.10 | 29.66 | 4.05 | 0.84 |
| SWE | t2 to t3 | Early Intervention | 27 | 30.37 | 4.80 | 29.78 | 4.27 | 0.85 |
| SWE | t2 to t3 | Delayed Intervention | 25 | 29.68 | 3.71 | 30.24 | 3.77 | 0.91 |
| DOF-BREVE-SR | t1 to t2 | Early Intervention | 27 | 6.67 | 1.34 | 7.05 | 1.49 | 0.86 |
| DOF-BREVE-SR | t1 to t2 | Delayed Intervention | 29 | 6.97 | 1.31 | 7.03 | 1.30 | 0.87 |
| DOF-BREVE-SR | t2 to t3 | Early Intervention | 27 | 7.05 | 1.49 | 7.04 | 1.39 | 0.94 |
| DOF-BREVE-SR | t2 to t3 | Delayed Intervention | 25 | 6.88 | 1.28 | 7.03 | 1.20 | 0.86 |

***Note.*** *Descriptive statistics are presented separately for the early and delayed intervention groups across t1 to t2 and t2 to t3 time intervals. n = number of participants with complete pre–post data for the respective outcome measure and time interval; Mean (pre) and SD (pre) = mean and standard deviation at the beginning of the respective time interval; Mean (post) and SD (post) = mean and standard deviation at the end of the respective time interval; r (pre–post) = correlation between pre- and post-assessment scores. These* statistical measures *were used to calculate between-group effect sizes.*

***Key:*** *BSE, Body Self-Efficacy Scale; DOF-BREVE-SR, Dunphy Outcomes Framework, self-report short version; ECog-12, 12-item Everyday Cognition Scale; FFA, Freiburg Mindfulness Inventory (German: Freiburger Fragebogen zur Achtsamkeit); HSI, Heidelberg State Inventory; IOS, Inclusion of Other in the Self Scale; JSS-4, 4-item Jenkins Sleep Scale; L1, General Life Satisfaction Short Scale (German: Kurzskala zur Erfassung der Allgemeinen Lebenszufriedenheit); LSNS-6, 6-item Lubben Social Network Scale; LS-S, Loneliness Scale-SOEP, Version of the German Socio-Economic Panel Study (SOEP); MAIA-2, Multidimensional Assessment of Interoceptive Awareness, Version 2; PASE, Physical Activity Scale for the Elderly; PSS, Perceived Stress Scale; PWB, Psychological Well-Being Scale; STAI, State-Trait Anxiety Inventory; SWE, General Self-Efficacy Scale (German: Skala zur Allgemeinen Selbstwirksamkeit); TFI, Tilburg Frailty Indicator; WLMT, Word List Memory Test adapted from the Consortium to Establish a Registry for Alzheimer's Disease (CERAD); t1, baseline/pre-intervention assessment; t2, post-intervention assessment; t3, follow-up assessment.*

### 1.4 References


Aron, A., Aron, E. N., & Smollan, D. (1992). Inclusion of Other in the Self Scale and the structure of interpersonal closeness. *Journal of Personality and Social Psychology*, *63*(4), 596–612. https://doi.org/10.1037/0022-3514.63.4.596

Beierlein, C., Kovaleva, A., László, Z., Kemper, C. J., & Rammstedt, B. (2015). *Eine Single-Item-Skala zur Erfassung der Allgemeinen Lebenszufriedenheit: Die Kurzskala Lebenszufriedenheit-1 (L-1)* (Zusammenstellung Sozialwissenschaftlicher Items Und Skalen (ZIS)) [Skalenbeschreibung]. GESIS – Leibniz-Institut für Sozialwissenschaften.

Buchheld, N. (2000). *Achtsamkeit in Vipassana-Meditation und Psychotherapie: Die Entwicklung des ‘Freiburger-Fragebogens zur Achtsamkeit’ (FFA)*. Peter Lang Verlag. https://www.peterlang.com/document/1090686

Dunphy, K., Lebre, P., Dumaresq, E., Schoenenberger-Howie, S. A., Geipel, J., & Koch, S. C. (2023). Reliability and short version of the Dunphy Outcomes Framework (DOF): Integrating the art and science of dance movement therapy. *The Arts in Psychotherapy*, *85*, 102063. https://doi.org/10.1016/j.aip.2023.102063

Eggart, M., Todd, J., & Valdés-Stauber, J. (2021). Validation of the Multidimensional Assessment of Interoceptive Awareness (MAIA-2) questionnaire in hospitalized patients with major depressive disorder. *PLOS ONE*, *16*(6), e0253913. https://doi.org/10.1371/journal.pone.0253913

Freitag, S., Schmidt, S., & Gobbens, R. J. J. (2016). Tilburg frailty indicator. German translation and psychometric testing. *Zeitschrift Für Gerontologie Und Geriatrie*, *49*(2), 86–93. https://doi.org/10.1007/s00391-015-0889-9

Fuchs, T., & Koch, S. C. (2014). Embodied affectivity: On moving and being moved. *Frontiers in Psychology*, *5*, 508. https://doi.org/10.3389/fpsyg.2014.00508

Hughes, M. E., Waite, L. J., Hawkley, L. C., & Cacioppo, J. T. (2004). A short scale for measuring loneliness in large surveys: Results from two population-based studies. *Research on Aging*, *26*(6), 655–672. https://doi.org/10.1177/0164027504268574

Jerusalem, M., & Schwarzer, R. (2003). *SWE - Skala zur Allgemeinen Selbstwirksamkeitserwartung* (Verfahrensdokumentation PSYNDEX Tests-Nr. 9001003). Leibniz-Institut für Psychologische Information und Dokumentation (ZPID). https://doi.org/https://doi.org/10.23668/psycharchives.307

Koch, S. C., Morlinghaus, K., & Fuchs, T. (2007). The joy dance: Specific effects of a single dance intervention on psychiatric patients with depression. *The Arts in Psychotherapy*, *34*(4), 340–349. https://doi.org/10.1016/j.aip.2007.07.001

Lubben, J. E. (1988). Assessing social networks among elderly populations. *Family & Community Health*, *11*(3), 42–52. https://doi.org/10.1097/00003727-198811000-00008

Lubben, J. E., Blozik, E., Gillmann, G., Iliffe, S., von Renteln Kruse, W., Beck, J. C., & Stuck, A. E. (2006). Performance of an abbreviated version of the Lubben Social Network Scale among three European community-dwelling older adult populations. *The Gerontologist*, *46*(4), 503–513. https://doi.org/10.1093/geront/46.4.503

Marchant, N. L., Barnhofer, T., Coueron, R., Wirth, M., Lutz, A., Arenaza-Urquijo, E. M., Collette, F., Poisnel, G., Demnitz-King, H., Schild, A.-K., Coll-Padros, N., Delphin-Combe, F., Whitfield, T., Schlosser, M., Gonneaud, J., Asselineau, J., Walker, Z., Krolak-Salmon, P., Molinuevo, J. L., … The Medit-

Ageing Research Group. (2021). Effects of a Mindfulness-Based Intervention versus Health Self-Management on Subclinical Anxiety in Older Adults with Subjective Cognitive Decline: The SCD-Well Randomized Superiority Trial. *Psychotherapy and Psychosomatics*, *90*(5), 341–350. https://doi.org/10.1159/000515669

Märki, A. (2004). *Entwicklung und Evaluation eines Beratungsinstrumentes zur Förderung der körperlichen Aktivität bei älteren Menschen unter Berücksichtigung des transtheoretischen Modells der Verhaltensänderung* [University of Basel]. https://doi.org/10.5451/UNIBAS-003300442

Mehling, W. E., Acree, M., Stewart, A., Silas, J., & Jones, A. (2018). The Multidimensional Assessment of Interoceptive Awareness, Version 2 (MAIA-2). *PLOS ONE*, *13*(12), e0208034. https://doi.org/10.1371/journal.pone.0208034

Morris, J. C., Heyman, A., Mohs, R. C., Hughes, J. P., van Belle, G., Fillenbaum, G., Mellits, E. D., & Clark, C. (1989). The Consortium to Establish a Registry for Alzheimer’s Disease (CERAD). Part I. Clinical and neuropsychological assessment of Alzheimer’s disease. *Neurology*, *39*(9), 1159–1165. https://doi.org/10.1212/wnl.39.9.1159

Morris, S. B. (2008). Estimating Effect Sizes From Pretest-Posttest-Control Group Designs. *Organizational Research Methods*, *11*(2), 364–386. https://doi.org/10.1177/1094428106291059

Morris, S. B., & DeShon, R. P. (2002). Combining effect size estimates in meta-analysis with repeated measures and independent-groups designs. *Psychological Methods*, *7*(1), 105–125. https://doi.org/10.1037/1082-989X.7.1.105

Richter, D., & Weinhardt, M. (2013). LS-S: Loneliness Scale-SOEP. In C. J. Kemper, E. Brähler, & M. Zenger (Eds), *Psychologische und sozialwissenschaftliche Kurzskalen: Standardisierte Erhebungsinstrumente für Wissenschaft und Praxis*. Medizinisch Wissenschaftliche Verlagsgesellschaft (MWV).

Ryff, C. D. (2014). Psychological well-being revisited: Advances in the science and practice of eudaimonia. *Psychotherapy and Psychosomatics*, *83*(1), 10–28. https://doi.org/10.1159/000353263

Ryff, C. D., & Keyes, C. L. M. (1995). The structure of psychological well-being revisited. *Journal of Personality and Social Psychology*, *69*(4), 719–727. https://doi.org/10.1037/0022-3514.69.4.719

Schneider, E. E., Schönfelder, S., Domke-Wolf, M., & Wessa, M. (2020). Measuring stress in clinical and nonclinical subjects using a German adaptation of the Perceived Stress Scale. *International Journal of Clinical and Health Psychology: IJCHP*, *20*(2), 173–181. https://doi.org/10.1016/j.ijchp.2020.03.004

Spielberger, C. D., Gorsuch, R., Lushene, R. E., Vagg, P. R., & Jacobs, G. A. (1983). *Manual for the State-Trait Anxiety Inventory*. Consulting Psychologists Press.

Tibubos, A. N., Zenger, M., Schmalbach, B., Beutel, M. E., & Brähler, E. (2020). Measurement invariance, validation and normative data of the Jenkins Sleep Scale-4 (JSS-4) in the German general population across the life span. *Journal of Psychosomatic Research*, *130*, 109933. https://doi.org/10.1016/j.jpsychores.2020.109933

Tomaszewski Farias, S., Mungas, D., Harvey, D. J., Simmons, A., Reed, B. R., & Decarli, C. (2011). The measurement of everyday cognition: Development and validation of a short form of the Everyday Cognition scales. *Alzheimer’s &*

*Dementia: The Journal of the Alzheimer’s Association*, *7*(6), 593–601. https://doi.org/10.1016/j.jalz.2011.02.007

Tomaszewski Farias, S., Mungas, D., Reed, B. R., Cahn-Weiner, D., Jagust, W., Baynes, K., & DeCarli, C. (2008). The measurement of everyday cognition (ECog): Scale development and psychometric properties. *Neuropsychology*, *22*(4), 531–544. https://doi.org/10.1037/0894-4105.22.4.531

Walach, H., Buchheld, N., Buttenmüller, V., Kleinknecht, N., & Schmidt, S. (2006). Measuring mindfulness—The Freiburg Mindfulness Inventory (FMI). *Personality and Individual Differences*, *40*(8), 1543–1555. https://doi.org/10.1016/j.paid.2005.11.025

Washburn, R. A., Smith, K. W., Jette, A. M., & Janney, C. A. (1993). The Physical Activity Scale for the Elderly (PASE): Development and evaluation. *Journal of Clinical Epidemiology*, *46*(2), 153–162. https://doi.org/10.1016/0895-4356(93)90053-4

Wirth, M., Stamer, S., Podolski, O., Maßalsky, A., Koch, S. C., & Klimecki, O. (2025). REMINDer randomized controlled study: Feasibility and impact of an online multimodal mind-body intervention in older adults. *Alzheimer’s & Dementia: Behavior & Socioeconomics of Aging*, *1*(3), e70032. https://doi.org/10.1002/bsa3.70032

Zsido, A. N., Teleki, S. A., Csokasi, K., Rozsa, S., & Bandi, S. A. (2020). Development of the short version of the spielberger state-trait anxiety inventory. *Psychiatry Research*, *291*, 113223. https://doi.org/10.1016/j.psychres.2020.113223
