## Supplement for "Advancing Scalable Dementia Prevention: Psychological Well-Being and Multidimensional Secondary Outcomes of the Online Arts- and Mindfulness-Based *REMIND*er Randomized Controlled Study"

### 1.1 Supplementary results of the monitoring and evaluation survey

#### *1.1.1 Weekly monitoring of well-being and satisfaction*

The voluntary weekly monitoring survey was completed by $n = 52$ participants at the first assessment, with the number of responses varying slightly across subsequent weeks.

**Table S4. Weekly monitoring of well-being (WHO-5) and satisfaction with the weekly intervention sessions by intervention group.**

| Measure, week (W) | Early group (AB) | Delayed group (BA) | Valid $n$ (AB / BA) |
| --- | --- | --- | --- |
| WHO-5, W1 | 67.85 (19.61) | 63.84 (20.08) | 27 / 25 |
| WHO-5, W2 | 67.57 (19.94) | 65.14 (20.87) | 28 / 21 |
| WHO-5, W3 | 66.57 (21.31) | 64.17 (19.28) | 28 / 23 |
| WHO-5, W4 | 67.14 (22.27) | 64.48 (21.14) | 28 / 25 |
| WHO-5, W5 | 68.86 (19.82) | 63.65 (18.33) | 28 / 23 |
| WHO-5, W6 | 66.81 (21.28) | 66.48 (22.22) | 27 / 21 |
| Satisfaction, W1 | 70.15 (24.12) | 78.28 (17.06) | 27 / 25 |
| Satisfaction, W2 | 74.29 (20.20) | 80.10 (15.86) | 28 / 21 |
| Satisfaction, W3 | 84.07 (15.76) | 83.87 (11.45) | 28 / 23 |
| Satisfaction, W4 | 80.43 (21.53) | 74.92 (21.41) | 28 / 24 |

| | | | |
|---|---|---|---|
| Satisfaction, W5 | 86.00 (16.62) | 84.13 (13.15) | 28 / 23 |
| Satisfaction, W6 | 84.30 (20.99) | 85.19 (16.00) | 27 / 21 |

***Note.*** *Values are mean (SD); n is the number of valid responses. Scores range from 0 to 100, with higher values indicating better well-being or greater satisfaction. The WHO-5 reference period was adapted to one week. W1–W6 indicate the intervention weeks.*
***Key:*** *AB, Early intervention Group; BA, Delayed intervention group; WHO-5, World Health Organization-Five Well-Being Index.*

#### *1.1.2 Post-intervention evaluation survey*

The voluntary post-intervention evaluation survey was completed by $n = 48$ participants. Responses to the closed-ended survey items are summarized in **Table S5**.

**Table S5. Absolute and relative frequencies of responses to the closed-ended post-intervention evaluation items.**

| Item | Response category | | | | |
|---|---|---|---|---|---|
| | 1 | 2 | 3 | 4 | 5 |
| **A. Satisfaction with technical implementation** | | | | | |
| **A1. Live-streamed format** | 40 (83.3%) | 8 (16.7%) | 0 (0.0%) | 0 (0.0%) | 0 (0.0%) |
| **A2. Technical support** | 43 (89.6%) | 3 (6.2%) | 2 (4.2%) | 0 (0.0%) | 0 (0.0%) |
| **A3. Video quality** | 44 (91.7%) | 4 (8.3%) | 0 (0.0%) | 0 (0.0%) | 0 (0.0%) |
| **A4. Audio quality** | 37 (77.1%) | 9 (18.8%) | 1 (2.1%) | 0 (0.0%) | 1 (2.1%) |
| **B. Overall program evaluation** | | | | | |
| **B1. General program satisfaction** | 20 (41.7%) | 22 (45.8%) | 4 (8.3%) | 0 (0.0%) | 2 (4.2%) |
| **B2. Program structure** | 25 (52.1%) | 18 (37.5%) | 4 (8.3%) | 0 (0.0%) | 1 (2.1%) |
| **B3. Ease of performing the activities** | 38 (79.2%) | 8 (16.7%) | 2 (4.2%) | 0 (0.0%) | 0 (0.0%) |

| | | | | | |
|---|---|---|---|---|---|
| **C. Future participation and program preferences** | | | | | |
| **C1. Future participation** | 29 (60.4%) | 12 (25.0%) | 6 (12.5%) | 1 (2.1%) | 0 (0.0%) |
| **C2. Preferred number of days per week** | 43 (89.6%) | 4 (8.3%) | 1 (2.1%) | | |
| **C3. Preferred group size** | 22 (45.8%) | 24 (50.0%) | 2 (4.2%) | | |
| **C4. Preferred program duration (weeks)** | 24 (50.0%) | 19 (39.6%) | 5 (10.4%) | | |

***Note:*** *For items in Part A and item B1, response categories were: 1 = Very satisfied, 2 = Satisfied, 3 = Neutral, 4 = Dissatisfied, and 5 = Very dissatisfied. For items B2, B3, and C1, response categories were: 1 = I completely agree, 2 = I agree, 3 = Neutral, 4 = I disagree, and 5 = I completely disagree. For item C2, response categories were: 1-2 days, 3-4 days, > 4 days. For item C3, response categories were: 5-10 participants, 11-15 participants, >15 participants. For item C4, response categories were: 4-6 weeks, 8-12 weeks, >12 weeks.*

#### *1.1.3 Qualitative survey responses*

Thematic categories and illustrative quotations from the open-ended post-intervention evaluation questions are presented in **Table S6**. Findings on perceived changes in everyday life (Question 5) are presented separately in **Table 3** of the main manuscript.

**Table S6. Thematic categories and illustrative participant quotations from the open-ended post-intervention evaluation questions.**

| | **Main Category: *Subcategory**** | **Illustrative Quotations (Original in German)** | **Illustrative Quotations (English Translation)** |
|---|---|---|---|
| **Q1:<br>Was hat Ihnen am Online-Übungsprogramm besonders gut gefallen?**<br><br>**(Q1: *What did you like best about the online program?)*** | Program Structure: *Group Structure* | „dass wir eine feste Gruppe waren, man also die Teilnehmerinnen und Teilnehmer ein bisschen kennenlernte. Dafür waren auch die Kleingruppen toll.“ (ID 1052) | “We were a close-knit group, so you got to know the participants a little bit. The small groups were great for that, too.” (ID 1052) |
| | Practice Elements: *Program Activities* | „...andere Bewegungsmuster kennenzulernen, Bewegung nach Musik | “...to get to know different movement patterns, moving to music (also on my own), feeling the |

| | | | |
|---|---|---|---|
| | | (auch allein), Verbindung Gefühl, Sinnlichkeit und Körper zu fühlen, bewusst zu Atmen“ (ID 1011) | connection between emotions, sensuality, and the body, and breathing consciously” (ID 1011) |
| | Implementation: *Guidance* | „Dass die Progression der Übungen erklärt wurde, also dass ich die Struktur des Kurses erkennen konnte. Ich habe die Übungen nicht einfach kopiert, sondern wusste, was ich tue. […]” (ID 1038) | “The fact that the progression of the exercises was explained, so that I could understand the structure of the course. I didn’t just copy the exercises; I knew what I was doing. […]” (ID 1038) |
| | Facilitators: *Charisma* | „Zwei sehr empathische Trainerinnen, die ihre Sessions authentisch und freundlich angeleitet haben“ (ID 1047) | “Two very empathetic instructors who led their sessions in an authentic and friendly manner” (ID 1047) |
| **Q2: Was hat Ihnen am Online-Übungsprogramm nicht so gut gefallen?**<br><br>**(Q2: *What did you like less about the online program?*)** | Program Structure: *Lack of Transparency Regarding Goals and Benefits* | „nicht zu wissen, für was [und] in welchen Situationen ich bestimmte Übungen anwenden könnte, natürlich habe ich bemerkt das mir Bewegung nach Musik psychisch und physisch guttut, aber all die anderen Bewegungsmuster (ungewohnte Schritte, ankommen / umschauen im Raum, Körperscann) usw.“ (ID 1011) | “not knowing what [and] in what situations I could use certain exercises, of course, I have noticed that moving to music is good for me mentally and physically, but all the other movement patterns (unfamiliar steps, arriving / looking around the room, body scan), etc.” (ID 1011) |
| | Program Structure: *Scheduling and Time Management* | „den Zeitpunkt um 11:00 fand ich so ziemlich Eden Tagesablauf störend, besser zu Beginn oder Ende des Tages legen…“ (ID 1073) | “I found the 11:00 a.m. time slot to be a bit disruptive to the daily routine; it would be better to schedule it at the beginning or end of the day...” (ID 1073) |
| | Practice Elements: *Program Activities* | „Ich habe Probleme mit Achtsamkeitsübungen. Ich empfinde wenig, mich beim Atmen zu beobachten oder meine Mitte zu spüren. […]” (ID 1008) | “I have difficulties with mindfulness exercises. I do not feel much when I try to observe my breathing or sense my center. […]” (ID 1008) |
| | Implementation: *Guidance* | „langatmige Erklärungen (z.B. die Schrittfolgen vor dem Bewegen mit Musik!)“ (ID 1081) | “Long-winded explanations (e.g., the sequence of steps before moving to the music!)” (ID 1081) |
| **Q3: Haben Sie Vorschläge, wie wir das Online-** | Program Structure: *Transparency* | „Es wäre schon ein Vorteil, wenn man vorher wüsste, was auf einem | “It would certainly be an advantage to know in advance what to expect. |

| | | | |
|---|---|---|---|
| **Übungsprogramm verbessern können?**<br><br>**(Q3: *Do you have any suggestions on how we can improve the online program?)*** | | zukommt. Oder die Gründe, für die Art des Programms kurz umrissen bekäme.“ (ID 1008)<br><br>„Ich fände am Anfang, also in der ersten Stunde, einen kleinen Input zu Zielen, Inhalten und Aufbau des Programms gut, soweit das möglich ist.“ (ID 1027) | Or to be given a brief outline of the reasons behind this type of program.” (ID 1008)<br><br>“I think it would be good to start off, that is, in the first session, with a brief overview of the program’s goals, content, and structure, as far as that’s possible.” (ID 1027) |
| | Implementation: *Social Interaction* | „eine kurze Runde (wirklich jeden einmal einschalten) vor Beginn jeder Sitzung wo jeder steht – damit mehr Kommunikation stattfindet“ (ID 1073) | “a quick round (making sure everyone gets a turn) at the start of each session to see where everyone stands, so that more communication takes place” (ID 1073) |
| | Practice Design: *Expansion of the Activity Content* | „Man könnte es vielleicht inhaltlich noch etwas straffen. Eventuell könnte man auch freiwillige Übungen anschließen für Teilnehmer, die sich körperlich unterfordert fühlen.“ (ID 1038)<br><br>„Weniger Achtsamkeitsübungen, mehr Übungen in Richtung Körperübungen.“ (ID 1041) | “Perhaps the content could be streamlined a bit more. It might also be possible to add optional exercises for participants who feel physically underchallenged.” (ID 1038)<br><br>“Fewer mindfulness exercises, more exercises on physical movement.” (ID 1041) |
| **Q4: Würden Sie das Online-Übungsprogramm anderen Personen in Ihrer Altersgruppe empfehlen? Wenn ja, warum?**<br><br>**(Q4: *Would you recommend the online program to others in your age group? If so, why?)*** | Recommendation Based on Social Aspects: *Social Interaction* | „Gute Möglichkeit zum Kennenlernen […]” (ID 1064) | “A great way to get to know each other […]” (ID 1064) |
| | Recommendation Based on Online Format: *Low-threshold Participation* | „Auf jeden Fall. Bei einem Online-Programm muss ich nicht irgendwo hinfahren. […]” (ID 1025) | “Absolutely. With an online program, I do not have to go anywhere. […]” (ID 1025) |
| | Recommendation Based on Psychological and Emotional Effects: *Promotion of Well-being* | „Ja, weil es einfach wohltut, Achtsamkeit und Bewegung zu praktizieren […]” (ID 1047) | “Yes, because it just feels good to practice mindfulness and movement […]” (ID 1047) |

| | | | |
|---|---|---|---|
| **Q5: Haben Sie nach dem Online-Übungsprogramm Veränderungen in Ihrem Alltag festgestellt? Wenn ja, bitte erläutern Sie diese.**<br><br>**(Q5: *Have you noticed any changes in your daily life since following the online program? If so, please describe them*.)** | See main manuscript | | |
| **Q6: Falls Sie technische Probleme während der Sitzungen hatten, können Sie diese gerne hier beschreiben.**<br><br>**(Q6: *If you experienced any technical issues during the sessions, please describe them*.)** | Access and Connectivity Issues | „bei einer Sitzung dauerte es über 8 bis 10 Minuten, bis ich nach Eingabe des Links im Meeting eingeloggt war ... kam deshalb etwas zu spät in die Runde - war aber nur einmal passiert“ (ID 1006) | “During one session, it took more than 8 to 10 minutes for me to log into the meeting after entering the link... so I joined the group a little late—but this only happened once” (ID 1006) |
| | Device- or Setting-related Problems | „den Hintergrund unscharf zu stellen, ist mir nicht gelungen! […]” (ID 1081) | “I did not manage to blur the background! […]” (ID 1081) |
| | Support from Technical Team | „Keine Probleme, die nicht sofort gelöst wurden. Danke auch an das Technikteam.“ (ID 1027) | “No problems that were not solved immediately. Thanks also to the technical team.” (ID 1027) |

***Note:*** **Main categories and corresponding subcategories derived from qualitative content analysis* (Mayring, 2022) *provide context for the illustrative quotations. The original German quotations were translated into English using DeepL Translator (DeepL SE, 2026) and reviewed for accuracy.*
***Key:*** *ID, Participant Identification Number.*

### 1.2 References


DeepL SE. (2026). *DeepL Translator*. https://www.deepl.com/de/translator

Mayring, P. (2022). *Qualitative Inhaltsanalyse: Grundlagen und Techniken* (13., überarbeitete Auflage). Beltz.
